# Estimating human-animal contact patterns relevant to zoonotic disease transmission in the general population

**DOI:** 10.64898/2026.12.11.26370203

**Authors:** Julia Gonzalez, Marion Debin, Laure Dommergues, W John Edmunds, Vittoria Colizza, Raphaëlle Metras

**Author notes:** **Corresponding authors** Julia Gonzalez, Raphaëlle Metras.

## Abstract

Accurately evaluating zoonotic pathogen transmission requires formally quantifying human-animal contacts. Current studies focus on high-risk groups and lack quantitative information, hindering assessment of zoonotic transmission risk for the general population. Here, we collected data on human-animal contacts nationwide in France in 2025 using online surveys, fitted a series of statistical regression models to estimate the number and determinants of human-animal contacts, and produced relevant contact matrices. Out of 7,815 participants, 68.3% reported have contact on a given day. Most contacts occurred with pets (87.1%), although contacts with a diversity of farm animals were also reported. Animal touching occurred mainly at home with pets, similarly for all age groups, while an increased number of contacts occurred in occupational settings, particularly for those working in the animal health, conservation, training and breeding sectors. Contacts were 1.7 and 3.9 times higher in the occupational group compared with the non-occupational group, for cats and dogs respectively, with the non-occupational group touching one animal or less on a given day. Regarding farm animals, the number of contacts peaked for adults working with domestic ruminants (median range 5.5-22.2), whilst most non-occupational contacts concerned poultry. We illustrate that large-scale data collection on human-animal contacts from the general population can improve zoonotic transmission risk assessment, and provides a benchmark to investigate further specific subgroups or socio-cultural settings.

## Introduction

The emergence of zoonotic diseases underscores the need to understand and quantify spillover to humans, in order to prepare for and respond to zoonotic threats. This requires assessing the pathogen transmission amongst animals, and from animals to humans using mathematical modelling calibrated with real-world data (1). Such data include demographic and infection information in hosts, which are usually collected in epidemiological studies or through surveillance systems, but also data necessary to estimate contacts between animals and humans allowing estimation of the transmission rates of zoonotic agents (2–6).

Whilst the study of human-animal interactions is a growing field of interest (7), human-animal interactions relevant to zoonotic transmission risk have been explored in limited geographical areas, in small rural communities or in targeted high-risk groups, using semi-quantitative approaches (8–11). Further studies have focused on pet owners, examining daily contacts (12, 13), or have investigated the psychological effects of animal contacts without considering animal exposure from an epidemiological perspective (14). Two studies have collected quantitative data on human-animal contacts relevant to infectious disease transmission (15, 16), but they have been conducted in a specific region (16) or in an urbanized setting (15), using contact diaries or interviewer-completed surveys, limiting the number of respondents; and they also did not investigate the context in which those contacts occurred. To date, the current lack of quantitative human-animal contacts estimations at a large scale, relevant to zoonotic diseases transmission precludes the assessment of zoonotic risk in the general population, and the identification of context-relevant high-risk groups, which are both useful in public health policy. In human population health, over the past two decades, contacts between humans have been estimated in multiple ways (using online surveys, direct observation, contact diaries), targeting different groups ranging from the general population to schools or healthcare settings (17–20), and have transformed the way human infectious diseases are modelled, guiding effective policies about disease prevention and control (18, 21–26). In this context, similarly documenting interactions between humans and animals has become a necessity in the field of zoonotic disease epidemiology.

Zoonotic transmission can occur by direct contact with infected animals, their fluids or tissues (touching, scratching, biting or via inhalation of particles), indirectly (through water, food, or fomites) or via arthropod vectors (1, 27). Although several routes of transmission may be involved for the same pathogen, direct contact with animals and their fluids is the most frequent, involving a range of pathogens with global public health impact (27). For example, influenza and COVID-19, which have demonstrated high potential for spread between humans, are transmitted by direct contact with fluids or inhalation of contaminated aerosols (28, 29), whilst Hantaviruses may be transmitted by inhalation of contaminated aerosols from excreta of infected reservoirs, such as rodents (30). Zoonotic diseases transmitted by animal bites or scratches include rabies (31) or, more commonly, cutaneous pasteurellosis with clinical forms varying from a local soft tissue infection and abscesses, to systemic infections in immunocompromised individuals (32).

Here, we present an original dataset on human-animal contact patterns relevant to direct zoonotic transmission routes, at home or elsewhere, as part of leisure activities or at work, that was collected using online surveys deployed at the national level in France. We developed and fitted a series of statistical models to disentangle factors associated with animal touching, and with an increased number of animal touching events, for a range of pet and farm animal species. We produced corresponding contact matrices, and identified subgroups at higher risk of zoonotic exposure. Besides generating a quantitative benchmark relevant to the general population, our study identifies context-relevant high-risk groups, provides essential information to improve the parametrization of zoonotic pathogen transmission models, as well as a framework that can be adapted elsewhere.

## Results

A total of 7,815 questionnaires were filled anonymously by participants over two cross-sectional studies, conducted in France in June and in November 2025 (See Methods and *SI Appendix*, Fig. S1). To provide some general context on exposure to animals, the questionnaire investigated first human-animal contact opportunities, that is, whether respondents had in their daily life, the possibility to touch animals, at home (i.e., by living with animals), and outside of home, through work or leisure activities. In a second step, to investigate actual human-animal contacts, respondents were asked the number of animals they physically touched on a given day.

### Data on human-animal contact opportunities

Household size ranged from 1 to 10 individuals (median 2, interquartile range IQR 2-4). Over half of households (52.9%, n = 4,133/7,815) had between 1 to 4 individuals and 1 to 4 animals, and 30.4% of the households (n = 2,380/7,815) had no animals (Fig. 1A). A total of 54.2% (n = 4,239/7,815) of participants reported having contact opportunities with animals at home (i.e., living with animals) only, 15.3% (n = 1,196/7,815) indicated to have contact opportunities with animals both at home and outside of home, the latter as part of work or during leisure activities. Participants having contact opportunities only outside of home represented 8.5% (n = 661/7,815) of the surveyed population, and 22.0% (n = 1,719/7,815) did not have any animal contact opportunities, neither at home nor outside of home. For participants reporting contact opportunities outside of home, the predominant settings were leisure and volunteering activities (73.6% of participants, n = 1,366/1,857), mainly described as occasional encounters with animals (from relatives or at the workplace), charity work and pet sitting, followed by occupational contacts only (22.1%, n = 410/1,857), and finally 4.4% (n = 81/1,857) declared contact opportunities both at work and during leisure or volunteering activities. In terms of species, participants lived mainly with cats (46.9%, n = 3,669/7,815) and dogs (33.6 %, n = 2,622/7,815); other species, such as fish, Galliformes and rabbits were reported by less than 7% participants (Fig. 1B). Outside of home, participants reported having opportunities of contacts most commonly with cats (15.8%, n = 1,237/7,815) and dogs (17.0%, n = 1,328/7,815) as well, while less than 4% participants reported other animals, such as rabbits and fish, besides equines, Galliformes, and cows (Fig. 1B). Finally, 6.1% (389/6,347) of adults with outside of home contact opportunities declared contact opportunities with dead animals.

**Fig. 1.**
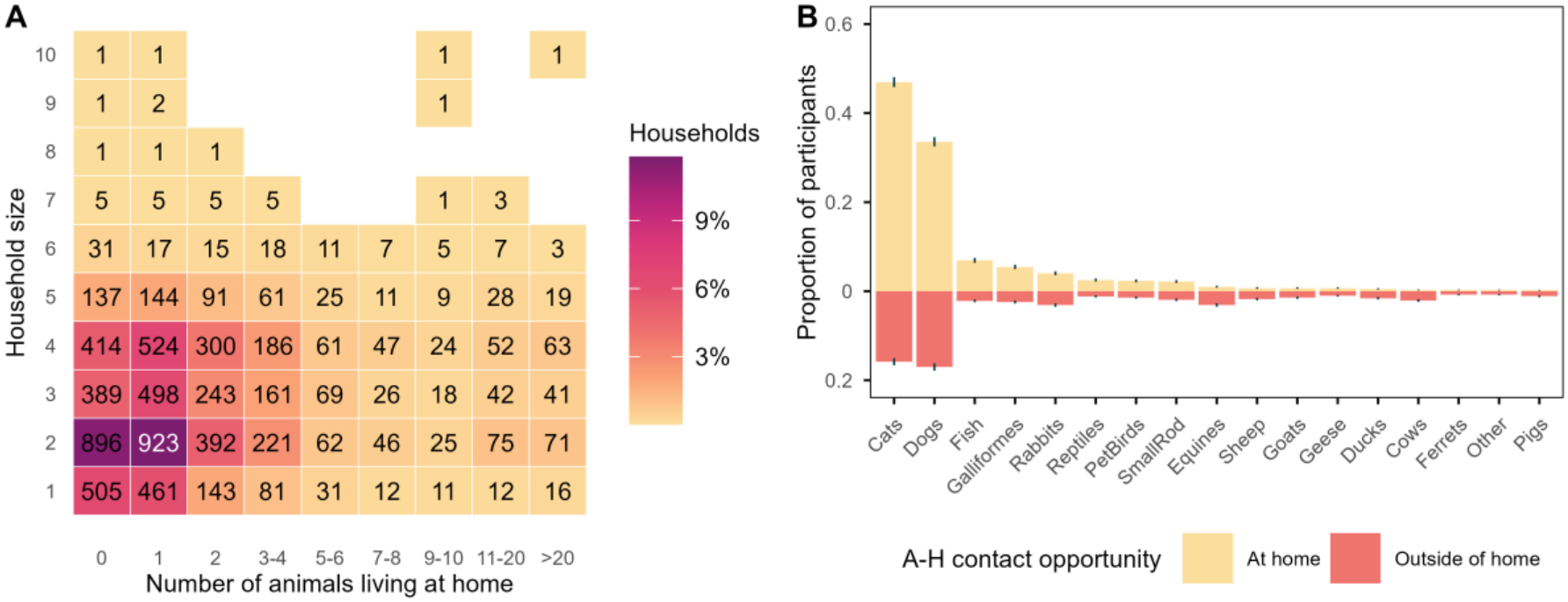
Household composition and settings for human-animal (H-A) contact opportunities by animal species. (A) Household composition presented as number of individuals (household size) and number of animals living in the household; the gradient color shows the overall proportion of households, and the corresponding numbers are shown in the cells (the maximum value is shown in white color). (B) Proportion of participants living with at least an animal (yellow bars) and having opportunity of contact with animals outside of home (orange bars), presented by animal species.

### Data on human-animal contacts

The patterns of human-animal contacts were investigated based on the number of animals participants reported to physically touch on a given day, and more precisely, the day prior to filling the questionnaire. Overall, 13,576 human-animal contacts were reported by 68.3% of participants (n = 5,340/7,815). A total of 11,826 (87.1%) contacts from 67.6% participants (n = 5,276/7,805 males and females) occurred with pets (*SI Appendix*, Fig. S2A), and 1,750 (12.9%) of contacts from 4.2% participants (n = 330/7,805 males and females) occurred with farm animals (*SI Appendix*, Fig. S2B). The distributions of the observed number of contacts by animal species suggested that participants mainly touched one pet on a given day (Fig. 2B-2H, for cats, dogs, rabbits, ferrets, small rodents, reptiles, pet birds), whereas at least 2-4 contacts with farm animals were reported (Fig. 2I-2P, for Galliformes, ducks, geese, pigs, cows, sheep, goats, equines). For pets, the majority of the contacts concerned cats and dogs (Fig. 2B-2C) (91.1%, n = 10,770/11,826), at home and outside of home, similarly in rural or urban areas, whereas contacts with other pet species (rabbits, ferrets, small rodents, reptiles and pet birds) were mostly at home (59.6%, n = 629/1,056) (*SI Appendix*, Fig. S2A). Most contacts with farm animals were recorded outside of home (67.8%, n = 1,187/1,750) (*SI Appendix*, Fig. S2B).

**Fig. 2.**
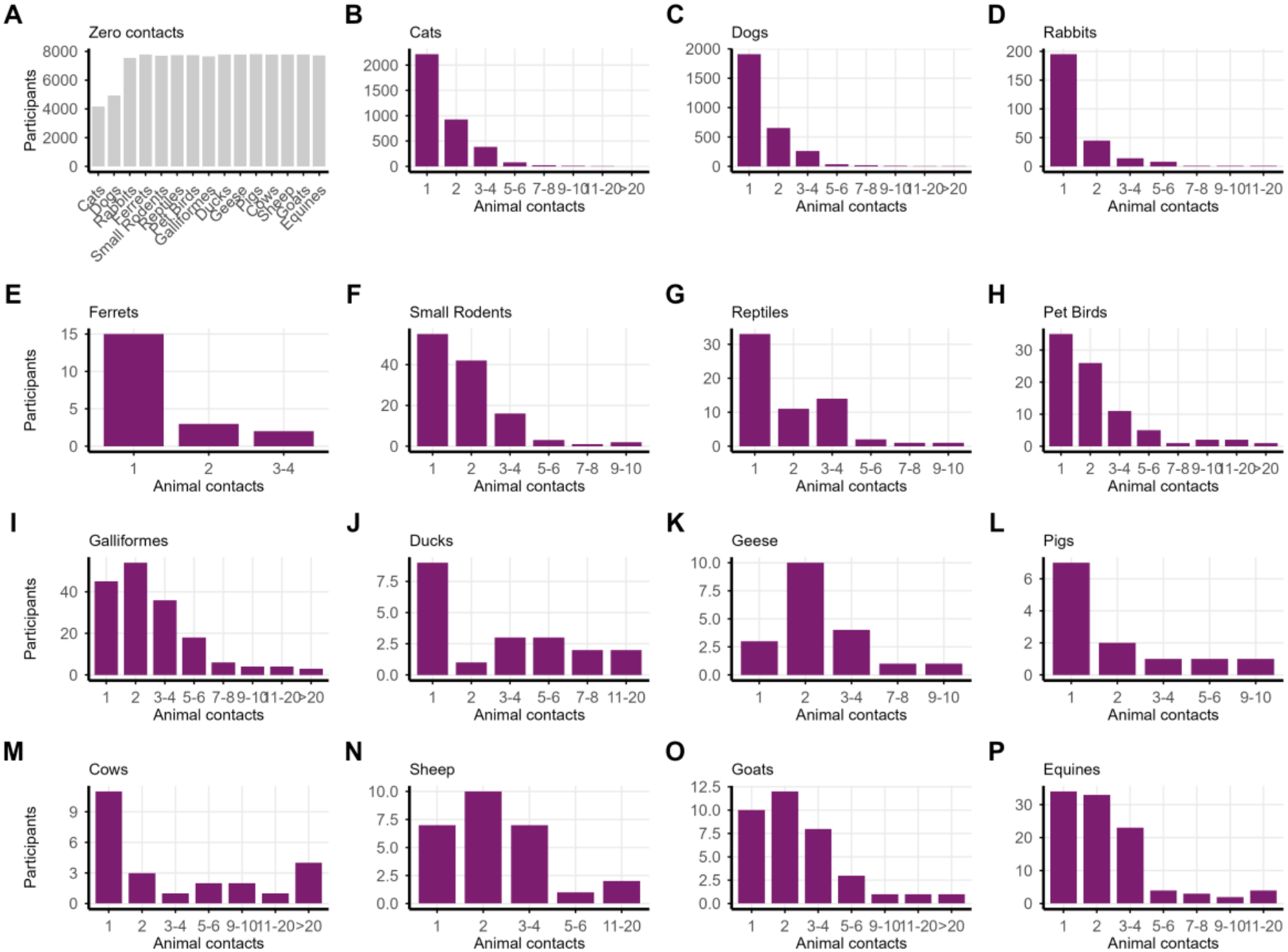
Distribution of the number of human-animal contacts reported on a given day, showed by animal species. (A) Number of participants without animal contacts on a given day, per species. For the subset of participants who reported at least one animal contact, (B-P) shows the distribution of contacts per participant on a given day, by animal species. B-H: pet animal species (cats, dogs, rabbits, ferrets, small rodents, reptiles, pet birds); I-P: farm animal species (Galliformes, ducks, geese, pigs, cows, sheep, goats, equines).

Galliformes were the species most touched among farm animals (Fig. 2I) (36.9%, n = 647/1,750), especially in rural areas and medium-sized cities; followed by cows and equines (*SI Appendix*, Fig. S2B). When summarized by human age group and animal species, the raw data suggested that median values of contacts at home (*SI Appendix*, Fig. S3A, S3B and Table S1) were lower than those occurring as part as leisure activities (*SI Appendix*, Fig. S3C, S3D and Table S2). In contrast, occupational exposure reported the highest median values, although they concerned fewer individuals (*SI Appendix*, Fig. S3E, S3F and Table S3). Finally, contacts with dead animals were reported by only 1.7% of the participating adults (n = 108/6,347). Those contacts were primarily associated with work-related activities in the sectors of animal health, conservation, breeding, as well as sales and consulting, and concerned mostly dead cats and dogs, as well as pigs and Galliformes.

### Estimated human-animal contacts and associated determinants

To model participants at higher risk of animal contacts and understand associated factors, we first developed and fitted a two-part statistical hurdle model, with a binomial and a truncated negative binomial part (see Methods and *SI Appendix*, Fig. S4, Tables S4 and S7), with the participant as unit of analysis and the number of reported contacts with live animals on a given day as the outcome variable (Fig. 3A). Subgroups at higher risk of exposure were then visualized by plotting simulated contact matrices showing the probability of contact (Fig. 3B and 3C) and the number of contacts (Fig. 3D-3F), stratified by the most significant factors. The result of the binomial part showed that touching at least one animal on a given day was mainly associated with living with an animal and, to a lesser extent, having animal contact opportunities outside of the home, as part of work or leisure activities, in rural areas, regardless of age group (*SI Appendix*, Fig. S4A, Tables S4-S6, and Fig. 3B and 3C). The results of the truncated negative binomial part indicated that having occupational exposure and living in rural areas were major drivers for a higher number of contacts on a given day, especially for participants with activities in animal health and conservation, as well as in the training and breeding sectors (*SI Appendix*, Fig. S4B and Table S7). The corresponding estimated contact matrices showed that the highest median estimated values of human-animal contacts on a given day in the occupational group ranged 3.8-4.1 for all adult age groups (Figure 3D and *SI Appendix* Table S8), in the training and breeding sectors (median ranging 3.0-4.3, Figure 3E and *SI Appendix* Table S9) except for the elderly, as well as in the animal sales and advising sectors for adults above 35 years-old (Figure 3E and *SI Appendix* Table S9). Finally, participants living in rural areas touched more than one animal per day, whilst the eldest group in cities were the least exposed (Figure 3F and *SI Appendix* Table S10). Children (3-17 years-old) were estimated having a higher number of animal contacts (median 3.6, interquartile range IQR 1.6-5.5) during leisure activities related to animal training and breeding, but also in other sectors such as animal health, conservation, sales and advising (Figure 3E and Table S9). Finally, participants touching cows and poultry were likely to have a higher number of animal contacts overall compared to those touching other animal species (*SI Appendix*, Fig. S4B and Table S7).

**Fig. 3.**
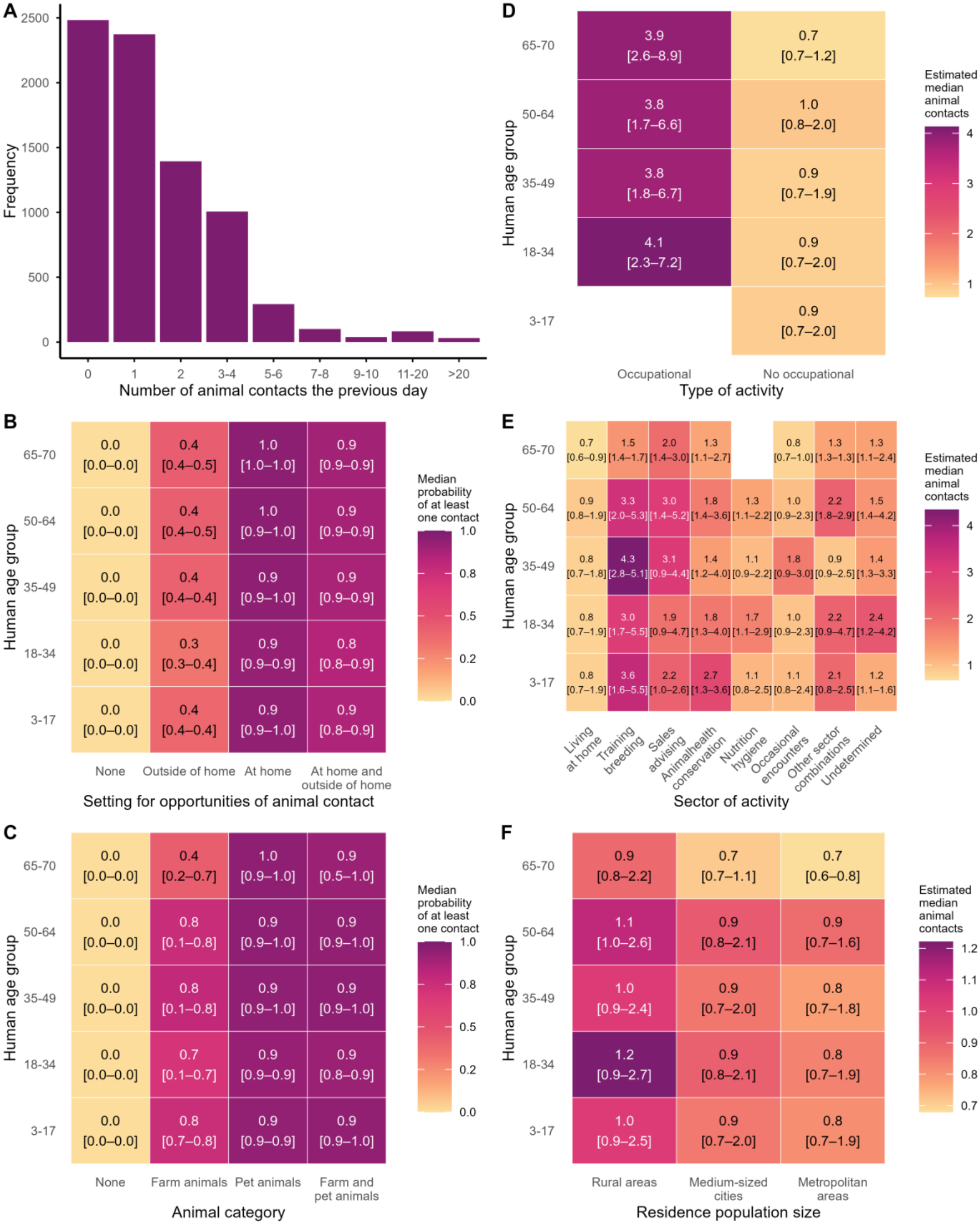
Simulated contact matrices resulting from the hurdle model. (A) Distribution of the observed number of contacts (combined at home and outside home) on a given day. Contact matrices resulting from the binomial part of the hurdle model show the median value of the probability of touching at least one animal on a given day and interquartile range [IQR] aggregated by human age groups and stratified by (B) setting for contact and (C) animal category. Contact matrices resulting from the truncated negative binomial part of the hurdle model show the median value of the number of animal contacts and interquartile range [IQR Q1-Q3] aggregated by human age groups, stratified by (D) occupational and non-occupational settings, (E) sector of activity, and (F) residence population size. All presented values, by cell but also sample size, are provided in *SI Appendix* Tables S5, S6 and S8-S10.

To allow further detailed analyses of animal contacts at the animal species level, we fitted two zero-truncated negative multinomial regression models (*SI Appendix*, Fig. S5), separately for pet and farm animals named as ‘pet model’ and ‘farm model’, using human age group, residence population size, number of human-human contacts and the setting for animal contact (occupational and non-occupational activity) as predictor variables (*SI Appendix*, Table S11). The resulting contact matrices highlighted a greater number of animal contacts in occupational settings (Fig. 4A and 4C and *SI Appendix* Tables S12 and S14) compared with non-occupational settings (that is, contacts at home and during leisure activities), for both pet and farm species, although most reported contacts concerned non-occupational activities (Fig. 4B and 4D and *SI Appendix* Tables S13 and S15). Regarding pet species, the median number of contacts on a given day peaked for dogs in the occupational group (medians 2.1-2.5, Fig. 4A and *SI Appendix* Fig. S6A and Table S12), which was 3.9 times higher than in the non-occupational group (Fig. 4B and *SI Appendix* Table S13). The non-occupational group reported to touch more cats (median ranging 0.9-1.1, Fig. 4B and *SI Appendix* Table S13) than dogs and other pets (represented by rabbits, ferrets, small rodents, reptiles and pet birds). The touching pattern of pet species was not affected by age (*SI Appendix* Fig. S6A). In contrast, the touching pattern of farm species varied across age-groups (*SI Appendix* Fig. S6B). The highest median number of contacts was reached for working adults touching domestic ruminants including cows, sheep and goats (18-64 years old, median ranging 5.5-22.2, Fig. 4C and *SI Appendix* Fig. S6B and Table S14), and to a lesser extent poultry (Galliformes, ducks and geese), especially in the elderly (median of 7.4 in adults aged 65-70 years old, Fig. 4C and *SI Appendix* Table S14). The non-occupational group reported fewer contacts but was primarily exposed to poultry (Fig. 4D, median ranging 1.2-2.9 contacts), driven mainly by children and older adults (3-17 years and 50-70 years old, Fig. 4D and *SI Appendix* Table S15), whilst young adults (18-34 years) were mostly exposed to domestic ruminants and equines (median 1.3 and 1.6 respectively, Fig. 4D and *SI Appendix* Table S15).

**Fig. 4.**
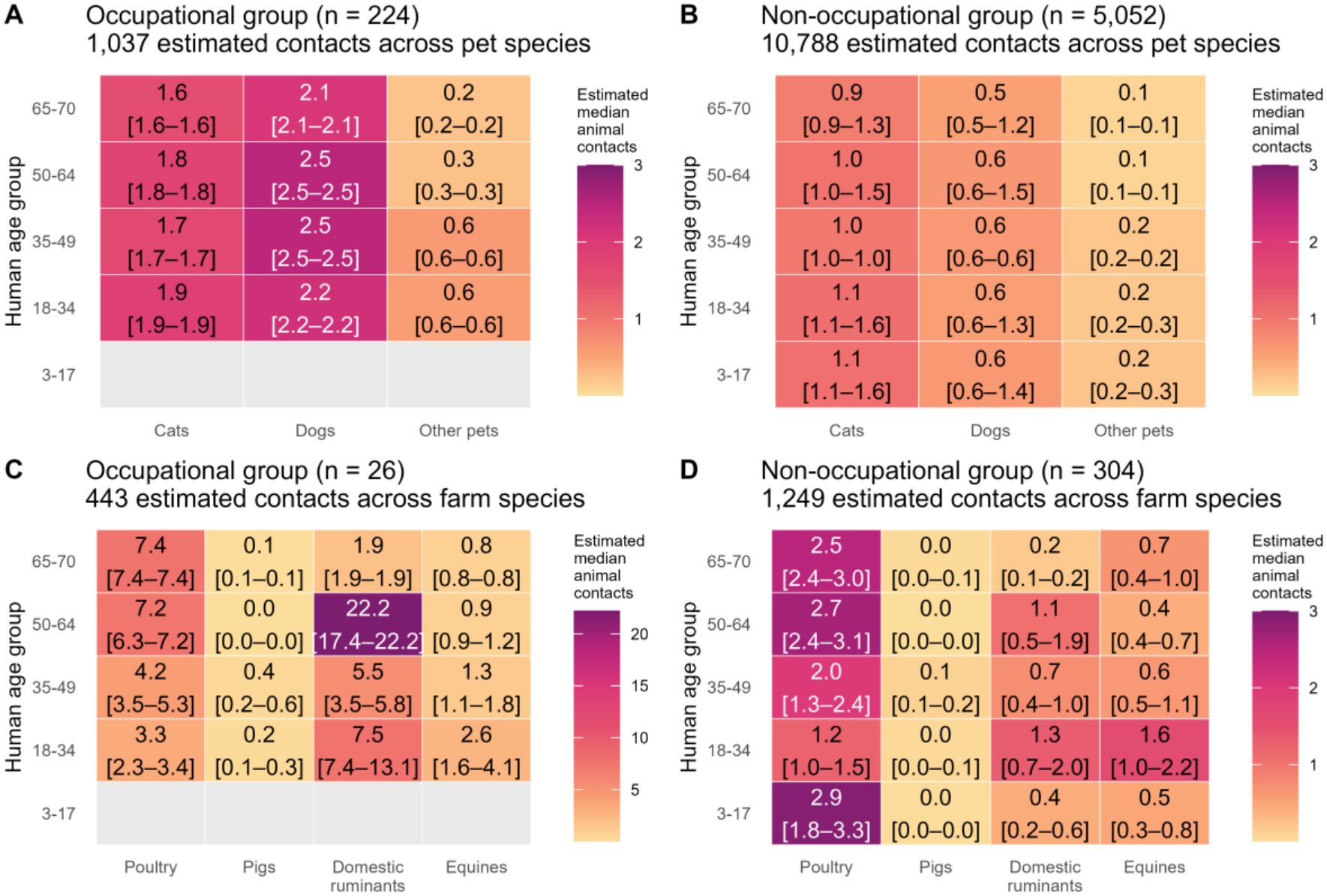
Simulated contact matrices at the animal species level resulting from the multinomial negative binomial models. (A, C) Estimated median value and interquartile range [IQR] of human-animal contacts number on a given day, per species in the occupational group, and (B-D) in the non-occupational group (contacts only at home or in leisure activities). Animal contacts with pet and farm species are shown in the top and bottom rows, respectively. “Other pets” include rabbits, ferrets, small rodents, reptiles and pet birds, “Poultry” include Galliformes, ducks and geese, and “Domestic ruminants” include cows, sheep and goats. Note that the scale is similar for panel A, B and D, but different in panel C. All presented values are provided in *SI Appendix* Table S12-S15.

## Discussion

We present a unique dataset that investigates human-animal contacts at the country-level and analyzed it to identify subgroups at higher risk of zoonotic exposure. We highlighted that almost two-thirds of the population had contact with at least one animal on a given day. The general population was mainly exposed to cats and dogs, as well as poultry. The occupational groups, although represented by fewer participants, were two to four times more exposed to cats, dogs and poultry than the non-occupational group. Furthermore, the population exposed to the highest number of animal contacts were occupational working adults touching domestic ruminants. Our study is useful to guide further investigations in high-risk occupational groups, as well as on the general population in contact with poultry, and illustrates the value of collecting context-relevant human-animal contact data useful to improve the estimation of zoonotic spillover transmission.

Two-thirds of our surveyed population reported to have been in contact with an animal on a given day, including 67.6% with pets and 4.2% participants with farm animals. This estimate was higher than estimates from previous two studies conducted in high-income area or urbanized settings, specifically in the Flemish region and Shanghai, where 49.4% and 17.7% of participants respectively reported touching an animal on a given day (15, 16). Although our estimate was mainly explained by a higher number of participants in contacts with cats and dogs, we also captured exposure to farm animals (12.9% of contacts overall, from 4.2% of participants), including poultry, cows, and equines, but also contacts with a larger diversity of other species, including ferrets, small rodents, reptiles, ducks, geese and goats. Those results are likely to be explained by our target population, mainland France, characterized not only by pet ownership in 61% of households (including 53% of people having a dog or a cat) (33), but also by an important rural sector with agricultural land covering over 50% of the territory and 21% of the population being rural (34, 35).

An important contribution of our study was to investigate occupational from non-occupational contacts with animals, that allowed to quantify that occupational groups, although composed of fewer individuals, were more exposed to animal contacts on a given day than the non-occupational groups, for both pets and farm animals. More precisely, contact matrices distinguished three subgroups at higher risk of exposure: a subgroup of working adults in contact with domestic ruminants, a subgroup of working adults in contact with poultry, and a subgroup of the general population exposed to poultry in non-occupational settings, either at home or during leisure activities. Those occupational subgroups at higher risk of zoonotic exposure with poultry and domestic ruminants likely represented agricultural workers in poultry and cattle or diary sectors in France (36, 37). In contrast, we found scarce representation of contact with pigs, possibly related to the lower exposure to animals on pig farms, which are more industrialized and automated than ruminant farms (38). Further studies, targeting specifically those groups, for example through farmers’ associations, would be beneficial to better characterize and quantify those at-risk behaviors (39). To this end, alternative tools to online surveys could be used to facilitate access to more isolated areas, offline functionality, and straightforward messaging, such as face-to-face interviews or phone calls (40, 41). Furthermore, a subgroup from the general population was identified with higher exposure to poultry as part of non-occupational activities.

Such contacts are likely to result from the growing trend of backyard poultry farming (42, 43), and better characterizing and quantifying those patterns could be implemented by approaching specific population in public events such as, markets, agricultural shows and local fairs (44). Several variables did not appear as major determinants of human-animal contacts, namely age, social contacts and season. We found that all age groups were equally likely to touch an animal on a given day and that the eldest group (65-70 years) was less likely to have multiple contacts than other age groups. These results are likely to be explained first by the fact that a high proportion of our study population, across all age groups, owned pets. Similarly, age did not appear as a strong driver in an urbanized settings where contacts with cats and dogs predominated (15). Furthermore, after accounting for the sector of activity, we captured age trends related to an increased number of contacts, specifically highlighting working adults and children as high-risk groups for being exposed to higher animal contacts, as noted in previous studies (8, 16). Nevertheless, the eldest group, representing a fraction of the retired population, was still identified in our study with fewer contacts than other age groups on a given day.

Furthermore, an increased number of between-human contacts has been associated with animal touching in previous studies (15, 16), allowing to identify potential ‘bridge’ groups of relevance for assessing epidemic and pandemic potential. Our survey, which did not aim at covering that aspect, collected social contacts information only as a categorical variable, probably precluding to capture a social contact-related trend. Indeed, efforts in our questionnaire focused on capturing settings of contacts, which had not been covered in past studies. In the future, we acknowledge that a precise collection of between-human contacts will be beneficial, especially in studies targeting specific high-risk groups or investigating specific zoonoses. Finally, we conducted two independent cross-sectional surveys, one in the warm (June) and one in the cold (November) season to investigate the seasonality of contacts. Like warmer seasons have shown to increase human exposure to the tick-borne transmission route (45), and cold season is likely to increase social contacts between humans (46), we wanted to investigate whether an increased mixing between humans and animals in the cold season was observed as well. However, no effect of seasonality was observed. We assume that evidencing human-animal proximity during the cold season, likely resulting from an increased time spent indoor, would be better captured using electronic sensors (47–49) or by investigating contact duration as a continuous variable, rather using, as we did, the actual number of contacts as a case definition.

A couple of limitations of our study related to the case definition we used as a contact. First, we defined contacts by physically touching an animal. To better characterize it and relate it to disease transmission, our questionnaire also collected information on the duration of contacts, as cumulative time for each participant and by species touched, using a categorical variable. This information could not be included in the modelling analysis, first because the categorical and cumulative nature of the data rendered the interpretation complex, but also because it was associated with other relevant variables (number of species and animal category). Second, to avoid administering a too long questionnaire and discourage participation, we did not investigate the vector-mediated route, or the indirect transmission route. However, the data on contact opportunities we collected as potential risk factors, that is living with or working with animals, provided a certain degree of proximity and measured, to some extent, sharing a similar environment. Whilst further studies should aim at improving the characterization of the duration of direct contacts, alternative tools, such as the wearable electronic sensors already used in hospital or school settings to measure between-humans contacts (47–49), would be useful to improve the quantification of shared environment with animals. Finally, we recommend collecting data on diverse transmission routes in focused studies, related to a specific zoonotic pathogen, in specific epidemiological contexts.

The information we collected in France by surveying the general population highlighted the importance of collecting information on a large number of species, as well as the importance of surveying the settings and sectors of human-animal contacts. Our estimates can be used to inform the development and calibration of zoonotic diseases transmission models relevant to public health, such as anti-microbial resistance associated with pet contacts in the general population (50); but also avian influenza, for which modelling zoonotic transmission has been highlighted as major existing gap (51). For the latter, our study highlights that the stratification of the human compartment as occupational and non-occupational groups, with contrasted exposure to animal species, will be major to consider, and provides corresponding benchmark values for initial calibration.

In conclusion, our study illustrates that human-animal online contact surveys can provide significant benchmark real-world data to better quantify zoonotic transmission. We propose a framework that can be adapted to focused subgroups and deployed at a large scale in further areas or countries, allowing to formally compare socio-cultural settings with regards to human exposure to zoonotic disease risk. By doing so, we pave the way towards the development of the next generation of context-relevant models of zoonotic transmission useful to inform public health policy, as between-humans contacts studies have allowed doing over the past 20 years (18, 21– 26, 52).

## Materials and Methods

### Ethics

The study has been approved by the research ethics committee of Sorbonne Université in May 2025 (comité d’éthique de la recherche de Sorbonne Université), registered under the number IRB00014283.

### Study design

We launched two anonymous cross-sectional surveys in June and in November 2025 from a panel of respondents selected as a representative sample of the population of mainland France. The two studies were launched in the warm and in the cold season to investigate potential seasonal effects. Sample size was calculated using the formula for single proportion (p), with 95% confidence level (Z=1.96), and with precision of 0.0045 (53), for each cross-sectional study. The proportion of participants touching poultry was chosen as a reference for the expected value (p=0.02) since it was the least reported species in a study targeting a similar high-income country population (16). Quota sampling was applied based on age, gender, socioeconomic status, and residence area representative of the general population of France, and the recruitment of participants was done using Bilendi (ISO certified 20252:2019) as the panel provider (54). The panel from which Bilendi selected participants contained 815,000 members, limiting the possibility that participants could be selected twice.

The questionnaire was divided into three sections (*SI Appendix*, Dataset S1): *Section 1* recorded participant demographics and household composition. *Section 2* covered general information regarding participants’ exposure to animals in general, which we also called human-animal ‘contact opportunity’. More specifically, we defined ‘contact opportunity’ as whether respondents had in their daily life, the possibility to touch animals, at home (that is, by living with animals), and outside of home, through work or leisure activities. *Section 3* investigated actual human-animal contacts, and respondents were asked the number of animals they physically touched on a given day, more precisely the day prior to filling the questionnaire to reduce recall bias. Thus, this information was collected for each participant at the species level. In sections 2 and 3, participants were requested to provide information on animal species, number of animals they touched, the cumulative touching time, the contact setting (at home or outside of home), and the occupational or leisure activities related to animal contact (*SI Appendix*, Dataset S1). The questionnaire was completed by participants within approximately 5 to 15 minutes, depending on the number of animals the participant had contact with. When children were surveyed, a parent or a legal representant was asked to fill the questionnaire with or on behalf of the child. The questionnaire was strictly anonymous, and we did not collect any data that could allow identification of participants.

### Data cleaning and description

Descriptive statistics were used to draw patterns of the surveyed populations, screening for any inconsistencies in the responses and checking for outlier values. Since we obtained similar patterns in both surveys, we presented the overall results from June and November merged in the descriptive analysis. We used contact data with terrestrial vertebrates for further analysis, so animals that were classified in the “other” categories, which mainly included invertebrates, such as bees or other insects, and “fish” were also removed from the analysis due to the variability in the number of contacts they referred to, which ranged from 1 to as many as 500 contacts recorded by a single participant.

### Modeling human-animals contacts

To explore human-animal contact patterns and understand associated factors, we fitted to the number of human-animal contacts reported on a given day (Fig. 3A, and *Section 3* of the questionnaire) a two-part statistical hurdle model that combined a binomial logistic model and a truncated negative binomial model (55). The binomial part of the model looked at factors associated with touching at least one animal on a given day, whilst the second part of the model estimated the number of contacts experienced. Details of how correlation among variables and model selection were performed are available in the *SI Appendix*, Supporting text). Moreover, to estimate the number of animal contacts at the species level, we fitted two negative multinomial regression models (56), for pet and farm animals separately, analyzing multivariate species-contact outcomes measured in those participants with at least one human-animal contact (*SI Appendix* Fig. S5). We considered “pet’ and “farm” only as analytical categories; they may not necessarily correspond to the actual animals’ roles, as some species could be classified as both pet and farm animals, such as backyard poultry and companion equines. The pet animals group modelled the number of contacts with cats, dogs, and other pets (represented by rabbits, ferrets, small rodents, reptiles and pet birds) (*SI Appendix* Fig. S5A-D), and the farm animal group modelled the number of contacts with poultry (Galliformes, ducks and geese), pigs, domestic ruminants (cows, sheep and goats), and equines (*SI Appendix* Fig. S5E-I). Resulting regression coefficients that link each predictor to the expected contacts for each single or group of species were exponentiated and presented as multiplicative ratios of expected contacts to describe the direction and magnitude of these associations (*SI Appendix* Fig. S6). Global predictor-level associations with the multivariate animal-species contact profile were assessed using Wald tests (57) (*SI Appendix* Table S11).

### Contact matrices

The estimated number of contacts per participant yielded from the above regression models were used to produce contact matrices, aggregated by human age group and the most significant factors. The median values of the number of human-animal contacts on a given day, along with interquartiles ranges (IQR) were presented. Average values were also provided in *SI Appendix* Tables S1-S3, S5, S6, S8-S10, S12-S15.

All statistical analyses were performed in RStudio version 2025.09.1. The hurdle model was fitted using the *hurdle* function from *pscl* package, and the zero-truncated multinomial using the *MGLMreg* function from *MGLM* package. AI tool ChatGPT (GPT-5.6, OpenAI) was used to assist with writing and debugging R scripts for statistical analyses. All AI-suggested code loops were verified with scientific references, and the authors assume full responsibility for the published analytical outputs.

### Data availability statement

The data will be made available on reasonable request upon publication in a peer-reviewed journal.

## Supporting information

All supplementary materials cited in the text

## Data Availability

All data produced in the present study will be available upon reasonable request to the authors, after publication in a peer-reviewed journal

## Acknowledgments

JG and this research are funded by Fondation Simone et Cino Del Duca de l’Institut de France that has been awarded to RM. We thank Bilendi for coding the questionnaire and conducting the data collection, and the Grippenet/Covidnet platform for their collaboration, as well as all participants who answered the survey.

## References

1. R. Métras, The value of “One Health” modelling in zoonotic diseases epidemiology and public health. C. R. Biol. 349, 223–229 (2026).

2. A. Desvars-Larrive, et al., A One Health framework for exploring zoonotic interactions demonstrated through a case study. Nat. Commun. 15, 5650 (2024).

3. World Health Organization (WHO), “Indicators for human exposures to zoonotic pathogens”. 10.2471/B09677. Licence: CC BY-NC-SA 3.0 IGO (World Health Organization, 2025).

4. C. Malkus, et al., Human-animal contact and zoonotic exposure from wild and domestic animals: A cross-sectional study in wildlife-rich areas of Bolivia, Chile, and Guatemala. One Health 22, 101438 (2026).

5. A. N. Ahmed, K. M. Fornace, T. Iwamura, K. A. Murray, Human animal contact, land use change and zoonotic disease risk: a protocol for systematic review. Syst. Rev. 14, 65 (2025).

6. H. Klim, et al., Quantifying human-animal contact rates in Malaysian Borneo: Influence of agricultural landscapes on contact with potential zoonotic disease reservoirs. Front. Epidemiol. 2, 1057047 (2023).

7. M. Simonen, Editorial: Animals and social interaction. Front. Sociol. 11 (2026).

8. G. Klous, A. Huss, D. J. J. Heederik, R. A. Coutinho, Human–livestock contacts and their relationship to transmission of zoonotic pathogens, a systematic review of literature. One Health 2, 65–76 (2016).

9. R. L. Muylaert, et al., Community health and human-animal contacts on the edges of Bwindi Impenetrable National Park, Uganda. PLOS ONE 16, e0254467 (2021).

10. G. Fournié, E. Høg, T. Barnett, D. U. Pfeiffer, P. Mangtani, A Systematic Review and Meta-Analysis of Practices Exposing Humans to Avian Influenza Viruses, Their Prevalence, and Rationale. Am. J. Trop. Med. Hyg. 97, 376–388 (2017).

11. A. N. Ahmed, K. Fornace, T. Iwamura, K. A. Murray, Human–animal contact to inform zoonotic disease risk across gradients of agricultural land use change in the Central River Region (CRR) of The Gambia (ZooContact): a formative study. Front. Public Health 12, 1424007 (2024).

12. P. Joosten, et al., Dogs and Their Owners Have Frequent and Intensive Contact. Int. J. Environ. Res. Public. Health 17, 4300 (2020).

13. M. Alvarado-Serrano, et al., Characterization of human-animal interactions among pet owners in Mexico from a One Health perspective: A cross-sectional study. One Health 22, 101426 (2026).

14. R. Marti, K. Hediger, E. Pauli, J. Hattendorf, Factors of pet ownership associated with human health: A representative cross-sectional survey of Switzerland. PloS One 21, e0352778 (2026).

15. J. Zhang, et al., Patterns of human social contact and contact with animals in Shanghai, China. Sci. Rep. 9, 15141 (2019).

16. Y. W. Kifle, et al., Animal Ownership and Touching Enrich the Context of Social Contacts Relevant to the Spread of Human Infectious Diseases. PLOS ONE 10, e0133461 (2015).

17. W. Edmunds, G. Kafatos, J. Wallinga, J. Mossong, Mixing patterns and the spread of close-contact infectious diseases. Emerg. Themes Epidemiol. 3, 10 (2006).

18. T. Hoang, et al., A Systematic Review of Social Contact Surveys to Inform Transmission Models of Close-contact Infections. Epidemiology 30, 723–736 (2019).

19. J. Mossong, et al., Social Contacts and Mixing Patterns Relevant to the Spread of Infectious Diseases. PLoS Med. 5, e74 (2008).

20. R. T. Mikolajczyk, M. K. Akmatov, S. Rastin, M. Kretzschmar, Social contacts of school children and the transmission of respiratory-spread pathogens. Epidemiol. Infect. 136, 813–822 (2008).

21. N. Hens, et al., Mining social mixing patterns for infectious disease models based on a two-day population survey in Belgium. BMC Infect. Dis. 9, 5 (2009).

22. A. Melegaro, M. Jit, N. Gay, E. Zagheni, W. J. Edmunds, What types of contacts are important for the spread of infections? Using contact survey data to explore European mixing patterns. Epidemics 3, 143–151 (2011).

23. A. Melegaro, et al., Social Contact Structures and Time Use Patterns in the Manicaland Province of Zimbabwe. PLOS ONE 12, e0170459 (2017).

24. L. Di Domenico, G. Pullano, C. E. Sabbatini, P.-Y. Boëlle, V. Colizza, Impact of lockdown on COVID-19 epidemic in Île-de-France and possible exit strategies. BMC Med. 18, 240 (2020).

25. T. Harris, et al., Untangling the contribution of survey design and demographic change to observed differences in age-stratified contact patterns. Epidemics 56, 100940 (2026).

26. L. Goodfellow, B. J. Quilty, K. van Zandvoort, W. J. Edmunds, Social contact patterns in the United Kingdom following the COVID-19 pandemic: The Reconnect cross-sectional survey. PLoS Med. 23, e1005038 (2026).

27. C. Cossaboom, R. Wallace, C. Behravesh, “Zoonotic Exposures: Bites, Scratches, and Other Hazards” in CDC Yellow Book 2026: Health Information for International Travel, Centers for Disease Control and Prevention, E. Halsey, Ed. (2025). Available at: https://www.cdc.gov/yellow-book/hcp/environmental-hazards-risks/zoonotic-exposures.html [Accessed October 12]

28. G. J. D. Smith, et al., Origins and evolutionary genomics of the 2009 swine-origin H1N1 influenza A epidemic. Nature 459, 1122–1125 (2009).

29. E. C. Holmes, The Emergence and Evolution of SARS-CoV-2. Annu. Rev. Virol. 11, 21–42 (2024).

30. ANRS Emerging Infectious Diseases (ANRS MIE), Hantaviruses. Dis. Pathog. (2026). Available at: https://anrs.fr/en/scientific-research/diseases-and-pathogens/hantaviruses/ [Accessed 20 August 2026].

31. World Health Organization (WHO), Rabies. Fact Sheet Rabies (2026). Available at: https://www.who.int/news-room/fact-sheets/detail/rabies [Accessed 20 October 2026].

32. M. Piorunek, B. Brajer-Luftmann, J. Walkowiak, Pasteurella Multocida Infection in Humans. Pathogens 12, 1210 (2023).

33. Fédération des Fabricants d’Aliments pour Chiens, Chats, Oiseaux et autres animaux familiers (FACCO), “Rapport annuel 2025” (FACCO, Paris, 2025). Available at: https://www.facco.fr/rapports-annuels/ [Accessed 31 July 2026].

34. Insee, Principales cultures en France − Transformations de l’agriculture et des consommations alimentaires. (2024). Available at: https://www.insee.fr/fr/statistiques/7728859?sommaire=7728903# [Accessed 27 November 2026].

35. World Bank, Rural population (% of total population) -France. World Bank Open Data (2025). Available at: https://data.worldbank.org [Accessed 27 November 2026].

36. Business France, INTERBEV: French Interprofessional Livestock and Meat Association. (2026). Available at: https://www.marketplace.businessfrance.fr/partner/index/partner/id/80/ [Accessed 22 October 2026].

37. Association Nationale Interprofessionnelle de la Volaille de Chair (ANVOL), Chiffres cles de la volaille. (2025). Available at: https://interpro-anvol.fr/chiffres/ [Accessed 27 November 2026].

38. A. Lang, P. Dupraz, Y. Tregaro, P.-M. Rosner, C. Perrot, “Les emplois directs et indirects liés à l’élevage français” in 150th EAAE Seminar: The Spatial Dimension in Analysing the Linkages between Agriculture, Rural Development and the Environment (Scotland’s Rural College & Teagasc, Edinburgh, UK, 2015), pp. 1–14

39. Y. S. Ooi, N. S. Md Nor, N. A. S. Feisal, W. Y. Cheah, From awareness to action: determinants of zoonotic risk perception and protective practices among farm and livestock workers. Front. Public Health 14 (2026).

40. Q. Xu, A. Amonsin, S. Jeamsripong, Knowledge, attitudes, and practices (KAP) of animal health staff and farmers towards brucellosis control in sheep and goat in China: A cross-sectional study. PLOS ONE 20, e0318270 (2025).

41. S. A. Squire, et al., Livestock farmers’ knowledge, attitudes and practices relating to zoonoses in the Coastal Savannah zone of Ghana. Int. Health 18, 294–304 (2026).

42. M. Souvestre, et al., Backyard poultry flocks in France: A diversity of owners and biosecurity practices. Prev. Vet. Med. 197, 105511 (2021).

43. C. Dumat, et al., Les poulaillers familiaux urbains : opportunités et limites de la convergence des usages dans un contexte interdisciplinaire de transition écologique. VertigO Rev. Int. En Sci. Environ. (2018). 10.4000/vertigo.21077.

44. J. A. Mahoney, N. J. O. Widmar, C. L. Bir, #GoingtotheFair: a social media listening analysis of agricultural fairs. Transl. Anim. Sci. 4, txaa139 (2020).

45. I. E. Suhanda, et al., Behavioural and environmental factors associated with the risk of human tick bites in the Grippenet/Covidnet cohort in France. BMC Public Health 26, 2940 (2026).

46. A. G. Kummer, et al., Evaluating Seasonal Variations in Human Contact Patterns and Their Impact on the Transmission of Respiratory Infectious Diseases. Influenza Other Respir. Viruses 18, e13301 (2024).

47. P. Vanhems, et al., Estimating potential infection transmission routes in hospital wards using wearable proximity sensors. PloS One 8, e73970 (2013).

48. R. Mastrandrea, J. Fournet, A. Barrat, Contact Patterns in a High School: A Comparison between Data Collected Using Wearable Sensors, Contact Diaries and Friendship Surveys. PLoS ONE 10, e0136497 (2015).

49. J. Stehlé, et al., High-Resolution Measurements of Face-to-Face Contact Patterns in a Primary School. PLOS ONE 6, e23176 (2011).

50. M. Jin, et al., Evidence for the transmission of antimicrobial resistant bacteria between humans and companion animals: A scoping review. One Health 17, 100593 (2023).

51. M. Wang, et al., Mechanistic modelling of highly pathogenic avian influenza: A scoping review revealing critical gaps in cross-species transmission models. PLOS One 21, e0347929 (2026).

52. J. Mossong, On the evolution of the company we keep: Implications for infectious disease modeling. PLOS Med. 23, e1005075 (2026).

53. B. R. Kirkwood, J. A. C. Sterne, “Calculation of required sample size” in Essential Medical Statistics, Chapter., 2nd Ed., (Blackwell Science, 2003), pp. 413–428.

54. Bilendi, Academic research and online sampling panels. (2025). Available at: https://www.bilendi.fr/academics.

55. A. Zeileis, C. Kleiber, S. Jackman, Regression Models for Count Data in R. J. Stat. Softw. 27 (2008).

56. J. Kim, Y. Zhang, J. Day, H. Zhou, MGLM: An R Package for Multivariate Categorical Data Analysis. R J. 10, 73 (2018).

57. Y. Zhang, H. Zhou, J. Zhou, W. Sun, Regression Models for Multivariate Count Data. J. Comput. Graph. Stat. 26, 1–13 (2017).

