## Supplementary material for "Estimating human-animal contact patterns relevant to zoonotic disease transmission in the general population": All supplementary materials cited in the text

***Corresponding authors**

Julia Gonzalez, email: julia.gonzalez-gonzalez@inserm.fr

Raphaëlle Metras, email: raphaelle.metras@inserm.fr

### Supporting Text

**Modeling human-animals contacts: Hurdle model**. For model selection, we included the candidate variables step by step, following a forward procedure. The survey season (June/November) and sociodemographic variables (age, gender, socioeconomic status, and residence area) were forced into both parts of the model, as being key variables considered in the study design. Then, we selected the best variables for the binomial part, including contact setting, animal category and the social contacts. Similarly, the second part of the model explored variables potentially associated with the increase of human-animal contacts, such as the type of activity (occupational/non-occupational), sector of activity, and the animal species touched on a given day. In some cases, we combined species reported by a few numbers of participants with another similar species or category: cats with ferrets (carnivores), small rodents with reptiles (unusual pets), poultry including Galliformes, ducks and geese, and small ruminants including sheep and goats. Correlations between variables were measured based on Cramér’s V. The highest Cramer’s V value (0. 72) corresponded to a combination of variables included in different parts of the model (contact setting and sector of activity), and thus was not a cause of concern. Cumulative contact time was also explored; however, it was associated, according to Cramer's V coefficient, with the variables “number of species touched” and the “animal category”, therefore cumulative touching time was not kept in the statistical model. Variable selection was conducted separately, first for the binomial part and then for the zero-truncated negative binomial part, and included the best combination based on the Akaike Information Criterion (AIC), where lower values indicated a better model fit.

#### Figures

**Fig. S1.** Pyramidal plot showing the distribution of the surveyed population, per age group and per gender (purple and orange horizontal bars), compared with the general population of metropolitan France according to national statistics (Institut national de la statistique et des études économiques, INSEE 2026) **(1)** (dashed black line).

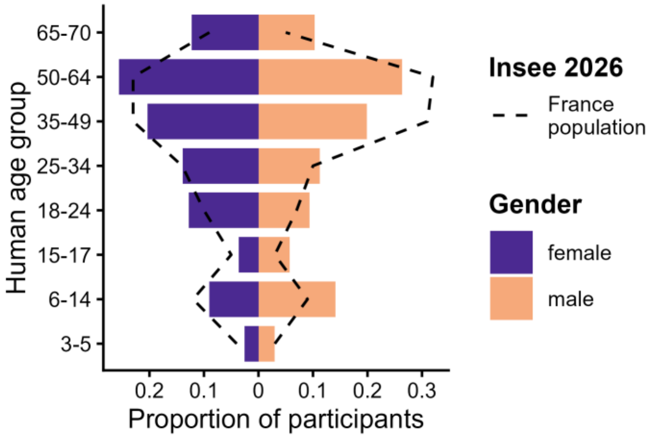

**Fig. S2**. **Sankey diagrams showing human-animal contact data collected on a given day.** (A) Pet animal species (87.1%, n = 11,826 contacts) and (B) farm animal species (12.9% n = 1,750 contacts), displayed by residence population size (Residence area) and sector of the activity related to the animal-human contact (Setting of A-H contact). The width of the ribbon is proportional to the total number of human-animal contacts reporting on a given day.

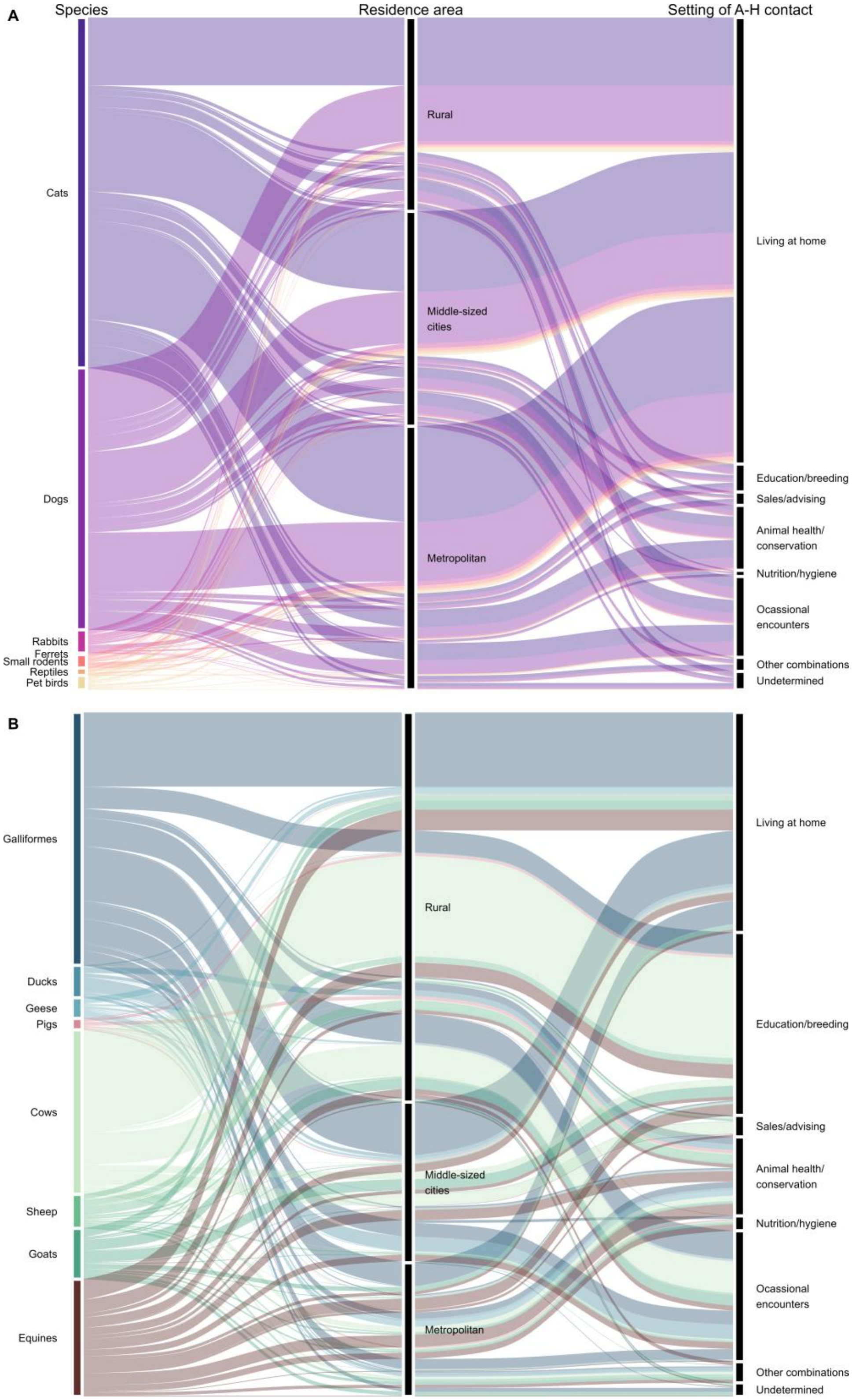

**Fig. S3. Raw data collected.** Contact matrices showing the observed median number of human-animal contacts (raw data) on a given day, reported by participants in the online survey: (A-B) at home for pets and farm animals, (C-D) outside of home during leisure activities for pets and farm animals, and (E-F) outside of home during occupational activities for pets and farm animals. The color gradient represents the median number of contacts on a given day per participant by age group and animal species. Noted that for the contacts at work (E-F) we only considered age groups above 18 years-old. Details of values are presented in *SI Appendix* Table S1-S3.

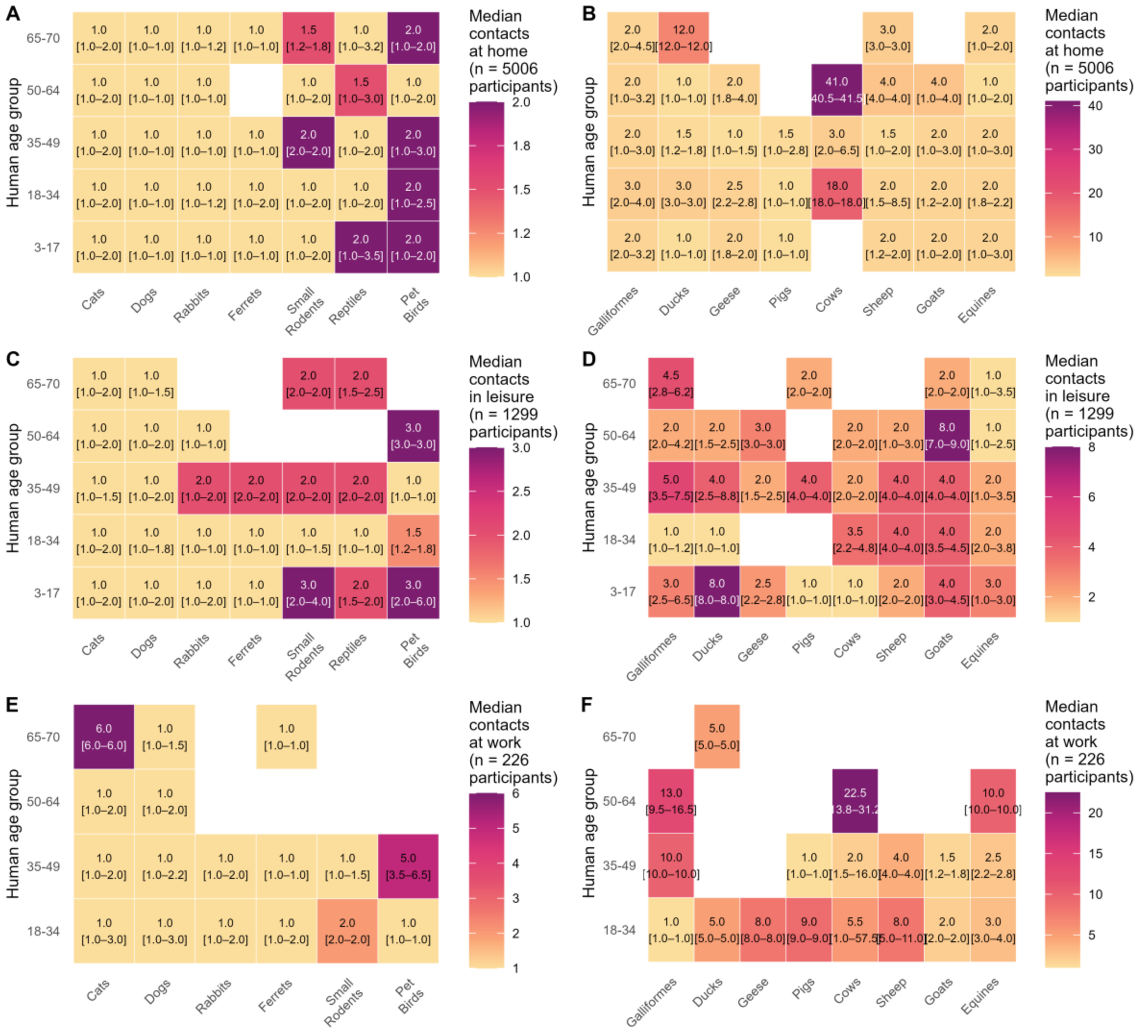

**Fig. S4. Results of the hurdle model** (A) Odd ratios (OR) for the probability of touching at least one animal on a given day, following a binomial model. (B) Incidence rate ratio (IRR) for the expected number of contacts on a given day, using a truncated negative binomial. Details of values are presented in SI Appendix Table S4 and S7.

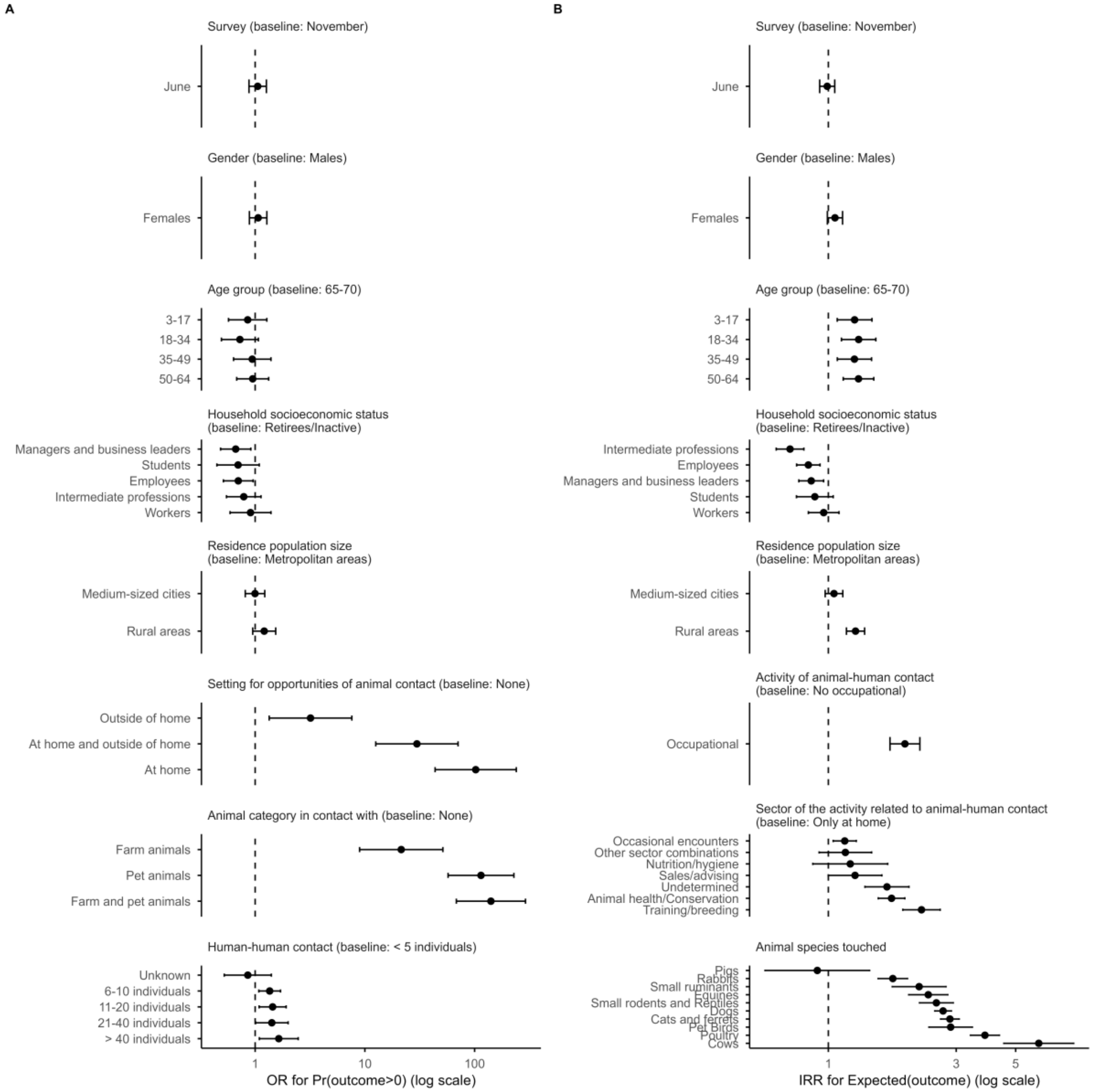

**Fig. S5. Results of negative multinomial regression models, by species. Observed (purple color) and estimated (salmon color) number of human-animal contacts at the animal species level.** (A) Distribution of the outcome used in the “pet species model”: total number of contacts with pet animal species on a given day (including both at home and outside of home), and split by species (B) cats, (C) dogs, and (D) other pets (rabbits, ferrets, small rodents, reptiles and pet birds). (E) Distribution of the outcome used in the “farm animal species model”: number of contacts with farm animal species on a given day (both at home and outside of home), and split by species (F) poultry (Galliformes, ducks, geese), (G) pigs, (H) domestic ruminants (cows, sheep and goats) and (I) equines.

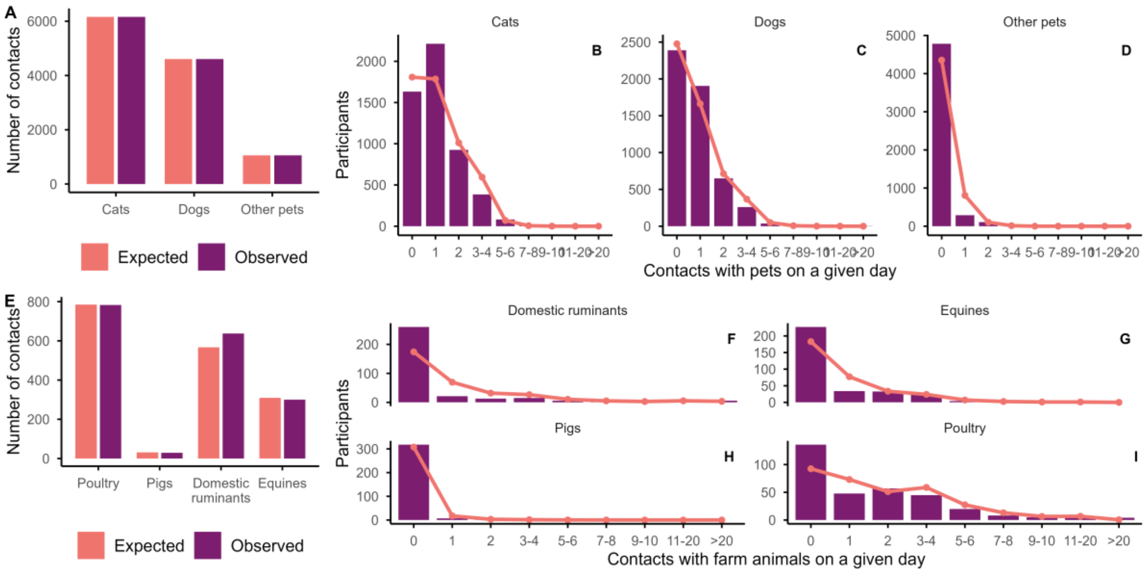

**Fig. S6. Results of the negative multinomial models**: heatmaps of the multiplicative ratios of expected contacts per animal single/group species presented as exponentiated regression (alpha) coefficients for each animal single/group species. (A) Results from the model for pet animals. (B) Results from the model for farm animals. Values equal to 1 indicate no association regarding the variable reference level. Details of coefficients are presented in *SI Appendix* Table S11.

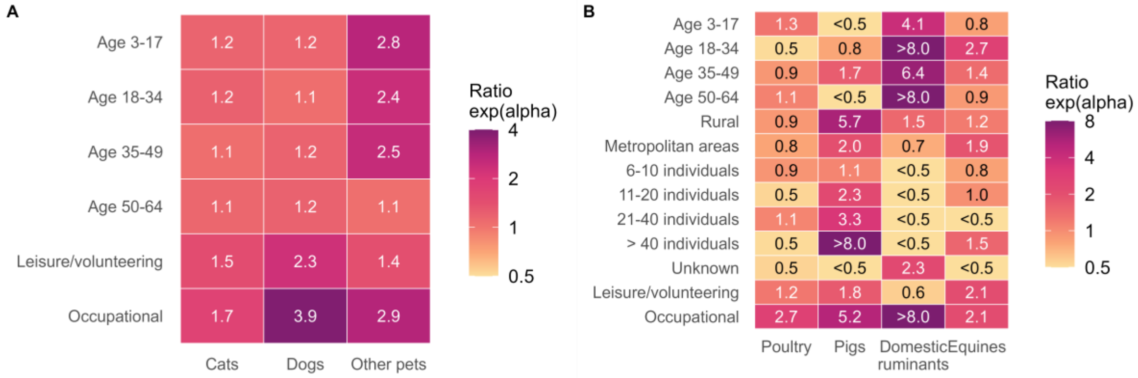

### Tables

**Table S1**. Raw data. Observed mean and median number of human-animal contacts (raw data) on a given day, reported by participants in the online survey, at home for pets and farm animals. The median and interquartile range [IQR] corresponds to the value displayed in the contact matrix in *SI Appendix* Fig. S3A and S3B and describe the distribution and heterogeneity of participant-specific fitted values within each subgroup.

| Pet animals | | | | Farm animals | | | |
|---|---|---|---|---|---|---|---|
| **Species** | **n** | **Estimated mean contacts** | **Estimated median contacts [IQR]** | **Species** | **n** | **Estimated mean contacts** | **Estimated median contacts [IQR]** |
| **Age 65-70** | | | | Galliformes | 11 | 3.4 | 2.0 [2.0-4.5] |
| Cats | 298 | 1.5 | 1.0 [1.0-2.0] | Ducks | 1 | 12 | 12.0 [12.0-12.0] |
| Dogs | 200 | 1.3 | 1.0 [1.0-1.0] | Geese | | | |
| Rabbits | 4 | 1.2 | 1.0 [1.0-1.2] | Pigs | | | |
| Ferrets | 2 | 1 | 1.0 [1.0-1.0] | Cows | | | |
| Small rodents | 2 | 1.5 | 1.5 [1.2-1.8] | Sheep | 1 | 3 | 3.0 [3.0-3.0] |
| Reptiles | 6 | 2 | 1.0 [1.0-3.2] | Goats | | | |
| Pet birds | 11 | 1.8 | 2.0 [1.0-2.0] | Equines | 5 | 1.6 | 2.0 [1.0-2.0] |
| **Age 50-64** | | | | Galliformes | 40 | 2.9 | 2.0 [1.0-3.2] |
| Cats | 828 | 1.5 | 1.0 [1.0-2.0] | Ducks | 2 | 1 | 1.0 [1.0-1.0] |
| Dogs | 632 | 1.3 | 1.0 [1.0-1.0] | Geese | 4 | 3.8 | 2.0 [1.8-4.0] |
| Rabbits | 28 | 1.3 | 1.0 [1.0-1.0] | Pigs | | | |
| Ferrets | | | | Cows | 2 | 41 | 41.0 [40.5-41.5] |
| Small rodents | 9 | 1.6 | 1.0 [1.0-2.0] | Sheep | 1 | 4 | 4.0 [4.0-4.0] |
| Reptiles | 12 | 1.9 | 1.5 [1.0-3.0] | Goats | 5 | 7 | 4.0 [1.0-4.0] |
| Pet birds | 19 | 2.7 | 1.0 [1.0-2.0] | Equines | 11 | 1.6 | 1.0 [1.0-2.0] |
| **Age 35-49** | | | | Galliformes | 36 | 2.9 | 2.0 [1.0-3.0] |
| Cats | 673 | 1.5 | 1.0 [1.0-2.0] | Ducks | 2 | 1.5 | 1.5 [1.2-1.8] |
| Dogs | 512 | 1.3 | 1.0 [1.0-1.0] | Geese | 3 | 1.3 | 1.0 [1.0-1.5] |
| Rabbits | 57 | 1.2 | 1.0 [1.0-1.0] | Pigs | 4 | 2.2 | 1.5 [1.0-2.8] |
| Ferrets | 4 | 1 | 1.0 [1.0-1.0] | Cows | 3 | 4.7 | 3.0 [2.0-6.5] |
| Small rodents | 26 | 2.2 | 2.0 [2.0-2.0] | Sheep | 6 | 1.5 | 1.5 [1.0-2.0] |

| | | | | | | | |
|---|---|---|---|---|---|---|---|
| Reptiles | 13 | 2.6 | 1.0 [1.0-2.0] | Goats | 8 | 3.8 | 2.0 [1.0-3.0] |
| Pet birds | 13 | 4.9 | 2.0 [1.0-3.0] | Equines | 16 | 3 | 2.0 [1.0-3.0] |
| **Age 18-34** | | | | Galliformes | 18 | 3.8 | 3.0 [2.0-4.0] |
| Cats | 869 | 1.5 | 1.0 [1.0-2.0] | Ducks | 1 | 3 | 3.0 [3.0-3.0] |
| Dogs | 566 | 1.3 | 1.0 [1.0-1.0] | Geese | 2 | 2.5 | 2.5 [2.2-2.8] |
| Rabbits | 72 | 1.7 | 1.0 [1.0-1.2] | Pigs | 1 | 1 | 1.0 [1.0-1.0] |
| Ferrets | 5 | 1.6 | 1.0 [1.0-2.0] | Cows | 1 | 18 | 18.0 [18.0-18.0] |
| Small rodents | 37 | 1.5 | 1.0 [1.0-2.0] | Sheep | 3 | 6 | 2.0 [1.5-8.5] |
| Reptiles | 14 | 1.9 | 1.0 [1.0-2.0] | Goats | 6 | 1.8 | 2.0 [1.2-2.0] |
| Pet birds | 19 | 2.8 | 2.0 [1.0-2.5] | Equines | 12 | 2.5 | 2.0 [1.8-2.2] |
| **Age 3-17** | | | | Galliformes | 40 | 2.8 | 2.0 [2.0-3.2] |
| Cats | 711 | 1.5 | 1.0 [1.0-2.0] | Ducks | 2 | 1 | 1.0 [1.0-1.0] |
| Dogs | 501 | 1.2 | 1.0 [1.0-1.0] | Geese | 4 | 1.8 | 2.0 [1.8-2.0] |
| Rabbits | 57 | 1.5 | 1.0 [1.0-1.0] | Pigs | 2 | 1 | 1.0 [1.0-1.0] |
| Ferrets | 2 | 1 | 1.0 [1.0-1.0] | Cows | | | |
| Small rodents | 31 | 1.9 | 1.0 [1.0-2.0] | Sheep | 6 | 1.8 | 2.0 [1.2-2.0] |
| Reptiles | 11 | 2.3 | 2.0 [1.0-3.5] | Goats | 5 | 1.6 | 2.0 [1.0-2.0] |
| Pet birds | 11 | 1.8 | 2.0 [1.0-2.0] | Equines | 11 | 2.4 | 2.0 [1.0-3.0] |

n = number of participants

**Table S2**. Raw data. Observed mean and median number of human-animal contacts (raw data) on a given day, reported by participants in the online survey, outside of home during leisure activities for pets and farm animals. The median and interquartile range [IQR] corresponds to the value displayed in the contact matrix in *SI Appendix* Fig. S3C and S3D and describe the distribution and heterogeneity of participant-specific fitted values within each subgroup.

| **Pet animals** | | | | **Farm animals** | | | |
| --- | --- | --- | --- | --- | --- | --- | --- |
| **Species** | **n** | **Estimated mean contacts** | **Estimated median contacts [IQR]** | **Species** | **n** | **Estimated mean contacts** | **Estimated median contacts [IQR]** |
| **Age 65-70** | | | | Galliformes | 2 | 4.5 | 4.5 [2.8-6.2] |
| Cats | 65 | 1.4 | 1.0 [1.0-2.0] | Ducks | | | |
| Dogs | 103 | 1.3 | 1.0 [1.0-1.5] | Geese | | | |
| Rabbits | | | | Pigs | 1 | 2 | 2.0 [2.0-2.0] |
| Ferrets | | | | Cows | | | |
| Small rodents | 1 | 2 | 2.0 [2.0-2.0] | Sheep | | | |
| Reptiles | 2 | 2 | 2.0 [1.5-2.5] | Goats | 1 | 2 | 2.0 [2.0-2.0] |
| Pet birds | | | | Equines | 3 | 2.7 | 1.0 [1.0-3.5] |
| **Age 50-64** | | | | Galliformes | 6 | 10.5 | 2.0 [2.0-4.2] |
| Cats | 172 | 1.6 | 1.0 [1.0-2.0] | Ducks | 2 | 2 | 2.0 [1.5-2.5] |
| Dogs | 231 | 1.5 | 1.0 [1.0-2.0] | Geese | 1 | 3 | 3.0 [3.0-3.0] |
| Rabbits | 7 | 1 | 1.0 [1.0-1.0] | Pigs | | | |
| Ferrets | | | | Cows | 1 | 2 | 2.0 [2.0-2.0] |
| Small rodents | | | | Sheep | 5 | 2.4 | 2.0 [1.0-3.0] |
| Reptiles | | | | Goats | 2 | 8 | 8.0 [7.0-9.0] |
| Pet birds | 2 | 3 | 3.0 [3.0-3.0] | Equines | 11 | 1.8 | 1.0 [1.0-2.5] |
| **Age 35-49** | | | | Galliformes | 4 | 6 | 5.0 [3.5-7.5] |
| Cats | 83 | 1.4 | 1.0 [1.0-1.5] | Ducks | 4 | 7.2 | 4.0 [2.5-8.8] |
| Dogs | 136 | 1.4 | 1.0 [1.0-2.0] | Geese | 3 | 2 | 2.0 [1.5-2.5] |
| Rabbits | 5 | 1.8 | 2.0 [1.0-2.0] | Pigs | 1 | 4 | 4.0 [4.0-4.0] |
| Ferrets | 1 | 2 | 2.0 [2.0-2.0] | Cows | 1 | 2 | 2.0 [2.0-2.0] |
| Small rodents | 1 | 2 | 2.0 [2.0-2.0] | Sheep | 1 | 4 | 4.0 [4.0-4.0] |

| | | | | | | | |
|---|---|---|---|---|---|---|---|
| Reptiles | 1 | 2 | 2.0 [2.0-2.0] | Goats | 1 | 4 | 4.0 [4.0-4.0] |
| Pet birds | 1 | 1 | 1.0 [1.0-1.0] | Equines | 8 | 2.9 | 2.0 [1.0-3.5] |
| **Age 18-34** | | | | Galliformes | 4 | 1.2 | 1.0 [1.0-1.2] |
| Cats | 173 | 1.4 | 1.0 [1.0-2.0] | Ducks | 2 | 1 | 1.0 [1.0-1.0] |
| Dogs | 154 | 1.4 | 1.0 [1.0-1.8] | Geese | | | |
| Rabbits | 9 | 1.3 | 1.0 [1.0-1.0] | Pigs | | | |
| Ferrets | 1 | 1 | 1.0 [1.0-1.0] | Cows | 2 | 3.5 | 3.5 [2.2-4.8] |
| Small rodents | 3 | 1.3 | 1.0 [1.0-1.5] | Sheep | 1 | 4 | 4.0 [4.0-4.0] |
| Reptiles | 1 | 1 | 1.0 [1.0-1.0] | Goats | 2 | 4 | 4.0 [3.5-4.5] |
| Pet birds | 2 | 1.5 | 1.5 [1.2-1.8] | Equines | 14 | 3.6 | 2.0 [2.0-3.8] |
| **Age 3-17** | | | | Galliformes | 7 | 10.3 | 3.0 [2.5-6.5] |
| Cats | 115 | 1.5 | 1.0 [1.0-2.0] | Ducks | 2 | 8 | 8.0 [8.0-8.0] |
| Dogs | 161 | 1.5 | 1.0 [1.0-2.0] | Geese | 2 | 2.5 | 2.5 [2.2-2.8] |
| Rabbits | 17 | 2 | 1.0 [1.0-2.0] | Pigs | 1 | 1 | 1.0 [1.0-1.0] |
| Ferrets | 1 | 1 | 1.0 [1.0-1.0] | Cows | 6 | 1 | 1.0 [1.0-1.0] |
| Small rodents | 5 | 2.8 | 3.0 [2.0-4.0] | Sheep | 1 | 2 | 2.0 [2.0-2.0] |
| Reptiles | 3 | 1.7 | 2.0 [1.5-2.0] | Goats | 3 | 3.7 | 4.0 [3.0-4.5] |
| Pet birds | 4 | 5 | 3.0 [2.0-6.0] | Equines | 9 | 2.4 | 3.0 [1.0-3.0] |

n = number of participants

**Table S3**. Raw data. Observed mean and median number of human-animal contacts (raw data) on a given day, reported by participants in the online survey, outside of home during occupational activities for pets and farm animals. The median and interquartile range [IQR] corresponds to the value displayed in the contact matrix in *SI Appendix* Fig. S3E and S3F and describe the distribution and heterogeneity of participant-specific fitted values within each subgroup. Noted that for these contacts at work we only considered age groups above 18 years-old.

| **Pet animals** | | | | **Farm animals** | | | |
| --- | --- | --- | --- | --- | --- | --- | --- |
| **Species** | **n** | **Estimated mean contacts** | **Estimated median contacts [IQR]** | **Species** | **n** | **Estimated mean contacts** | **Estimated median contacts [IQR]** |
| **Age 65-70** | | | | Galliformes | | | |
| Cats | 1 | 6 | 6.0 [6.0-6.0] | Ducks | 1 | 5 | 5.0 [5.0-5.0] |
| Dogs | 3 | 1.3 | 1.0 [1.0-1.5] | Geese | | | |
| Rabbits | | | | Pigs | | | |
| Ferrets | 1 | 1 | 1.0 [1.0-1.0] | Cows | | | |
| Small rodents | | | | Sheep | | | |
| Reptiles | | | | Goats | | | |
| Pet birds | | | | Equines | | | |
| **Age 50-64** | | | | Galliformes | 2 | 13 | 13.0 [9.5-16.5] |
| Cats | 22 | 1.6 | 1.0 [1.0-2.0] | Ducks | | | |
| Dogs | 29 | 1.8 | 1.0 [1.0-2.0] | Geese | | | |
| Rabbits | | | | Pigs | | | |
| Ferrets | | | | Cows | 2 | 22.5 | 22.5 [13.8-31.2] |
| Small rodents | | | | Sheep | | | |
| Reptiles | | | | Goats | | | |
| Pet birds | | | | Equines | 1 | 10 | 10.0 [10.0-10.0] |
| **Age 35-49** | | | | Galliformes | 1 | 10 | 10.0 [10.0-10.0] |
| Cats | 32 | 1.8 | 1.0 [1.0-2.0] | Ducks | | | |
| Dogs | 56 | 1.9 | 1.0 [1.0-2.2] | Geese | | | |
| Rabbits | 4 | 2 | 1.0 [1.0-2.0] | Pigs | 1 | 1 | 1.0 [1.0-1.0] |
| Ferrets | 1 | 1 | 1.0 [1.0-1.0] | Cows | 3 | 11 | 2.0 [1.5-16.0] |
| Small rodents | 3 | 1.3 | 1.0 [1.0-1.5] | Sheep | 1 | 4 | 4.0 [4.0-4.0] |
| Reptiles | | | | Goats | 2 | 1.5 | 1.5 [1.2-1.8] |

| | | | | | | | |
|---|---|---|---|---|---|---|---|
| Pet birds | 2 | 5 | 5.0 [3.5-6.5] | Equines | 2 | 2.5 | 2.5 [2.2-2.8] |
| **Age 18-34** | | | | Galliformes | 1 | 1 | 1.0 [1.0-1.0] |
| Cats | 56 | 2.5 | 1.0 [1.0-3.0] | Ducks | 1 | 5 | 5.0 [5.0-5.0] |
| Dogs | 77 | 2.9 | 1.0 [1.0-3.0] | Geese | 1 | 8 | 8.0 [8.0-8.0] |
| Rabbits | 15 | 1.6 | 1.0 [1.0-2.0] | Pigs | 1 | 9 | 9.0 [9.0-9.0] |
| Ferrets | 3 | 1.7 | 1.0 [1.0-2.0] | Cows | 4 | 53 | 5.5 [1.0-57.5] |
| Small rodents | 5 | 3.4 | 2.0 [2.0-2.0] | Sheep | 2 | 8 | 8.0 [5.0-11.0] |
| Reptiles | | | | Goats | 1 | 2 | 2.0 [2.0-2.0] |
| Pet birds | 2 | 1 | 1.0 [1.0-1.0] | Equines | 5 | 6.4 | 3.0 [3.0-4.0] |

n = number of participants

**Table S4**. Results from the binomial part of the hurdle model. Odd ratios (OR) for the probability of touching at least one animal on a given day are displayed in the *SI Appendix* Fig. S4A.

| Variable | Level | OR result | *p*-value |
| --- | --- | --- | --- |
| Season survey | November | baseline | - |
| | June | 1.04 (0.87-1.25) | 0.654 |
| Gender | Males | baseline | - |
| | Females | 1.07 (0.89-1.28) | 0.491 |
| Age group | 65-70 years | baseline | - |
| | 50-64 years | 0.98 (0.70-1.36) | 0.89 |
| | 35-49 years | 0.96 (0.65-1.41) | 0.831 |
| | 18-34 years | 0.71 (0.48-1.05) | 0.085 |
| | 3-17 years | 0.84 (0.57-1.26) | 0.404 |
| Household socioeconomic status | Retirees/Inactive | baseline | - |
| | Managers and business leaders | 0.65 (0.47-0.89) | 0.007 |
| | Intermediate professions | 0.81 (0.56-1.15) | 0.238 |
| | Employees | 0.70 (0.51-0.96) | 0.025 |
| | Workers | 0.91 (0.59-1.38) | 0.646 |
| | Students | 0.74 (0.47-1.15) | 0.179 |
| Residence population size | Metropolitan areas | baseline | - |
| | Medium-sized | 0.98 (0.80-1.20) | 0.847 |
| | Rural areas | 1.22 (0.96-1.56) | 0.1 |
| Setting for opportunities of animal contact | None | baseline | - |
| | Outside of home | 1.42 (0.89-2.28) | 0.145 |
| | At home and outside of home | 14.40 (8.98-23.10) | <0.001 |
| | At home | 37.43 (23.86-58.71) | <0.001 |
| Animal category in contact with | None | baseline | - |
| | Farm animals | 31.45 (13.55-73.00) | <0.001 |
| | Pet animals | 149.77 (77.73-288.58) | <0.001 |
| | Farm and pet animals | 164.66 (82.93-326.93) | <0.001 |
| Human-human contacts | < 5 individuals | baseline | - |
| | 6-10 individuals | 1.31 (1.05-1.65) | 0.019 |
| | 11-20 individuals | 1.44 (1.08-1.91) | 0.012 |
| | 21-40 individuals | 1.42 (1.01-2.00) | 0.045 |
| | > 40 individuals | 1.64 (1.09-2.47) | 0.018 |
| | Unknown | 0.89 (0.54-1.46) | 0.637 |

**Table S5**. Mean and median probability of touching at least one animal on a given day for each age-group / setting for opportunities of animal contact combination from the binomial part of the hurdle model. The median and interquartile range [IQR] corresponds to the value displayed in the contact matrix in Fig. 3B and describe the distribution and heterogeneity of participant-specific fitted values within each subgroup.

| Setting for contact | n | Mean probability | Median probability [IQR] |
| --- | --- | --- | --- |
| **Age 65-70** | | | |
| None | 272 | 0 | 0.0 [0.0-0.0] |
| Outside of home | 120 | 0.4 | 0.4 [0.4-0.5] |
| At home | 404 | 0.9 | 1.0 [1.0-1.0] |
| At home and outside of home | 88 | 0.9 | 0.9 [0.9-0.9] |
| **Age 50-64** | | | |
| None | 494 | 0 | 0.0 [0.0-0.0] |
| Outside of home | 145 | 0.4 | 0.4 [0.4-0.5] |
| At home | 1152 | 0.9 | 1.0 [0.9-1.0] |
| At home and outside of home | 234 | 0.9 | 0.9 [0.9-0.9] |
| **Age 35-49** | | | |
| None | 368 | 0 | 0.0 [0.0-0.0] |
| Outside of home | 77 | 0.4 | 0.4 [0.4-0.4] |
| At home | 922 | 0.9 | 0.9 [0.9-1.0] |
| At home and outside of home | 203 | 0.9 | 0.9 [0.9-0.9] |
| **Age 18-34** | | | |
| None | 337 | 0 | 0.0 [0.0-0.0] |
| Outside of home | 98 | 0.3 | 0.3 [0.3-0.4] |
| At home | 1149 | 0.9 | 0.9 [0.9-0.9] |
| At home and outside of home | 274 | 0.8 | 0.8 [0.8-0.9] |
| **Age 3-17** | | | |
| None | 309 | 0 | 0.0 [0.0-0.0] |
| Outside of home | 57 | 0.4 | 0.4 [0.4-0.4] |
| At home | 927 | 0.9 | 0.9 [0.9-1.0] |
| At home and outside of home | 175 | 0.9 | 0.9 [0.8-0.9] |

n = number of participants

**Table S6**. Mean and median probability of touching at least one animal on a given day for each age-group / animal category combination from the binomial part of the hurdle model. The median and interquartile range [IQR] corresponds to the value displayed in the contact matrix in Fig. 3C and describe the distribution and heterogeneity of participant-specific fitted values within each subgroup.

| Animal category | n | Mean probability | Median probability [IQR] |
| --- | --- | --- | --- |
| **Age 65-70** | | | |
| None | 266 | 0 | 0.0 [0.0-0.0] |
| Farm animals | 4 | 0.4 | 0.4 [0.2-0.7] |
| Pet animals | 540 | 0.8 | 1.0 [0.9-1.0] |
| Farm and pet animals | 74 | 0.8 | 0.9 [0.5-1.0] |
| **Age 50-64** | | | |
| None | 488 | 0 | 0.0 [0.0-0.0] |
| Farm animals | 24 | 0.5 | 0.8 [0.1-0.8] |
| Pet animals | 1304 | 0.9 | 0.9 [0.9-1.0] |
| Farm and pet animals | 209 | 0.9 | 0.9 [0.9-1.0] |
| **Age 35-49** | | | |
| None | 359 | 0 | 0.0 [0.0-0.0] |
| Farm animals | 23 | 0.6 | 0.8 [0.1-0.8] |
| Pet animals | 1005 | 0.9 | 0.9 [0.9-1.0] |
| Farm and pet animals | 183 | 0.9 | 0.9 [0.9-1.0] |
| **Age 18-34** | | | |
| None | 322 | 0 | 0.0 [0.0-0.0] |
| Farm animals | 19 | 0.5 | 0.7 [0.1-0.7] |
| Pet animals | 1276 | 0.9 | 0.9 [0.9-0.9] |
| Farm and pet animals | 241 | 0.8 | 0.9 [0.8-0.9] |
| **Age 3-17** | | | |
| None | 315 | 0 | 0.0 [0.0-0.0] |
| Farm animals | 17 | 0.7 | 0.8 [0.7-0.8] |
| Pet animals | 961 | 0.9 | 0.9 [0.9-0.9] |
| Farm and pet animals | 175 | 0.9 | 0.9 [0.9-1.0] |

n = number of participants

**Table S7**. Results from the truncated negative binomial part of the hurdle model. Incidence rate ratio (IRR) for the expected number of contacts on a given day are displayed in the *SI Appendix* Fig. S4B.

| Variable | Level | IRR result | *p*-value |
| --- | --- | --- | --- |
| Season survey | November | baseline | - |
| | June | 0.99 (0.93-1.06) | 0.763 |
| Gender | Males | baseline | - |
| | Females | 1.06 (0.99-1.13) | 0.088 |
| Age group | 65-70 years | baseline | - |
| | 50-64 years | 1.30 (1.14-1.48) | <0.001 |
| | 35-49 years | 1.25 (1.08-1.45) | 0.003 |
| | 18-34 years | 1.30 (1.12-1.50) | <0.001 |
| | 3-17 years | 1.25 (1.08-1.45) | 0.003 |
| Household socioeconomic status | Retirees/Inactive | baseline | - |
| | Managers and business leaders | 0.86 (0.78-0.96) | 0.007 |
| | Intermediate professions | 0.72 (0.64-0.81) | <0.001 |
| | Employees | 0.84 (0.76-0.93) | <0.001 |
| | Workers | 0.96 (0.84-1.10) | 0.55 |
| | Students | 0.89 (0.76-1.04) | 0.149 |
| Residence population size | Metropolitan areas | baseline | - |
| | Medium-sized | 1.05 (0.97-1.13) | 0.212 |
| | Rural areas | 1.26 (1.17-1.37) | <0.001 |
| Activity of animal-human contact | No occupational | baseline | - |
| | Occupational | 1.93 (1.70-2.19) | <0.001 |
| Sector of the activity related to the animal-human contact | Only at home | baseline | - |
| | Undetermined | 1.65 (1.37-2.00) | <0.001 |
| | Other sector combinations | 1.16 (0.92-1.45) | 0.203 |
| | Training/breeding | 2.23 (1.90-2.61) | <0.001 |
| | Sales/advising | 1.26 (1.00-1.58) | 0.051 |
| | Animal health/Conservation | 1.72 (1.54-1.93) | <0.001 |
| | Nutrition/hygiene | 1.21 (0.87-1.67) | 0.252 |
| | Occasional encounters | 1.15 (1.04-1.27) | 0.006 |
| Animal species touched | Cats and ferrets | 2.84 (2.62-3.08) | <0.001 |
| | Dogs | 2.68 (2.49-2.88) | <0.001 |
| | Rabbits | 1.74 (1.53-1.97) | <0.001 |
| | Small rodents and reptiles | 2.53 (2.19-2.92) | <0.001 |
| | Pet birds | 2.86 (2.37-3.45) | <0.001 |
| | Poultry | 3.84 (3.39-4.35) | <0.001 |
| | Pigs | 0.91 (0.58-1.43) | 0.679 |
| | Cows | 6.10 (4.52-8.23) | <0.001 |
| | Small ruminants | 2.18 (1.73-2.75) | <0.001 |
| | Equines | 2.36 (1.99-2.79) | <0.001 |

**Table S8**. Estimated mean and median number of human-animal contacts for each age-group / occupational settings combination from the truncated negative binomial part of the hurdle model. The median and interquartile range [IQR] corresponds to the value displayed in the contact matrix in Fig. 3D and describe the distribution and heterogeneity of participant-specific fitted values within each subgroup. Noted that for these contacts at work we only considered age groups above 18 years-old.

| Occupational setting | n | Estimated total contacts | Estimated mean contacts | Estimated median contacts [IQR] |
| --- | --- | --- | --- | --- |
| **Age 65-70** | | | | |
| Occupational | 3 | 19 | 6.3 | 3.9 [2.6-8.9] |
| No occupational | 517 | 766.5 | 1.5 | 0.7 [0.7-1.2] |
| **Age 50-64** | | | | |
| Occupational | 43 | 209.6 | 4.9 | 3.8 [1.7-6.6] |
| No occupational | 1317 | 2277 | 1.7 | 1.0 [0.8-2.0] |
| **Age 35-49** | | | | |
| Occupational | 72 | 828.2 | 11.5 | 3.8 [1.8-6.7] |
| No occupational | 1008 | 1891 | 1.9 | 0.9 [0.7-1.9] |
| **Age 18-34** | | | | |
| Occupational | 108 | 4429.3 | 41 | 4.1 [2.3-7.2] |
| No occupational | 1216 | 2281.8 | 1.9 | 0.9 [0.7-2.0] |
| **Age 3-17** | | | | |
| Occupational | | | | |
| No occupational | 1038 | 2774.7 | 2.7 | 0.9 [0.7-2.0] |

n = number of participants

**Table S9**. Estimated mean and median number of human-animal contacts for each age-group / sector of activity combination from the truncated negative binomial part of the hurdle model. The median and interquartile range [IQR] corresponds to the value displayed in the contact matrix in Fig. 3E and describe the distribution and heterogeneity of participant-specific fitted values within each subgroup.

| Sector of activity | n | Estimated total contacts | Estimated mean contacts | Estimated median contacts [IQR] |
| --- | --- | --- | --- | --- |
| **Age 65-70** | | | | |
| Living at home | 365 | 391 | 1.1 | 0.7 [0.6-0.9] |
| Education/breeding | 9 | 22.9 | 2.5 | 1.5 [1.4-1.7] |
| Sales/advising | 3 | 6.7 | 2.2 | 2.0 [1.4-3.0] |
| Animal health/ conservation | 26 | 185.5 | 7.1 | 1.3 [1.1-2.7] |
| Occasional encounters | 89 | 125 | 1.4 | 0.8 [0.7-1.0] |
| Other sector combinations | 1 | 1.3 | 1.3 | 1.3 [1.3-1.3] |
| Undetermined | 27 | 53.1 | 2.0 | 1.3 [1.1-2.4] |
| **Age 50-64** | | | | |
| Living at home | 1049 | 1583.7 | 1.5 | 0.9 [0.8-1.9] |
| Education/breeding | 23 | 157.7 | 6.9 | 3.3 [2.0-5.3] |
| Sales/advising | 11 | 46.1 | 4.2 | 3.0 [1.4-5.2] |
| Animal health/ conservation | 63 | 185.9 | 3 | 1.8 [1.4-3.6] |
| Nutrition/hygiene | 7 | 19.4 | 2.8 | 1.3 [1.1-2.2] |
| Occasional encounters | 161 | 362.1 | 2.2 | 1.0 [0.9-2.3] |
| Other sector combinations | 8 | 22.9 | 2.9 | 2.2 [1.8-2.9] |
| Undetermined | 38 | 108.9 | 2.9 | 1.5 [1.4-4.2] |
| **Age 35-49** | | | | |
| Living at home | 807 | 1132.4 | 1.4 | 0.8 [0.7-1.8] |
| Education/breeding | 27 | 304.2 | 11.3 | 4.3 [2.8-5.1] |
| Sales/advising | 10 | 33.9 | 3.4 | 3.1 [0.9-4.4] |
| Animal health/ conservation | 61 | 505.8 | 8.3 | 1.4 [1.2-4.0] |
| Nutrition/hygiene | 14 | 95.5 | 6.8 | 1.1 [0.9-2.2] |
| Occasional encounters | 122 | 531.6 | 4.4 | 1.8 [0.9-3.0] |
| Other sector combinations | 16 | 29.8 | 1.9 | 0.9 [0.9-2.5] |
| Undetermined | 23 | 86.1 | 3.7 | 1.4 [1.3-3.3] |
| **Age 18-34** | | | | |
| Living at home | 924 | 1432.1 | 1.5 | 0.8 [0.7-1.9] |
| Education/breeding | 52 | 416.6 | 8 | 3.0 [1.7-5.5] |
| Sales/advising | 29 | 145.1 | 5 | 1.9 [0.9-4.7] |
| Animal health/ conservation | 126 | 4162.7 | 33 | 1.8 [1.3-4.0] |
| Nutrition/hygiene | 11 | 39.3 | 3.6 | 1.7 [1.1-2.9] |

| | | | | |
|---|---|---|---|---|
| Occasional encounters | 132 | 228.9 | 1.7 | 1.0 [0.9-2.3] |
| Other sector combinations | 29 | 225 | 7.8 | 2.2 [0.9-4.7] |
| Undetermined | 21 | 61.4 | 2.9 | 2.4 [1.2-4.2] |
| **Age 3-17** | | | | |
| Living at home | 791 | 1275.5 | 1.6 | 0.8 [0.7-1.9] |
| Education/breeding | 24 | 421.4 | 17.6 | 3.6 [1.6-5.5] |
| Sales/advising | 22 | 128.5 | 5.8 | 2.2 [1.0-2.6] |
| Animal health/ conservation | 61 | 256.6 | 4.2 | 2.7 [1.3-3.6] |
| Nutrition/hygiene | 13 | 29.3 | 2.3 | 1.1 [0.8-2.5] |
| Occasional encounters | 89 | 536.3 | 6 | 1.1 [0.8-2.4] |
| Other sector combinations | 29 | 107.5 | 3.7 | 2.1 [0.8-2.5] |
| Undetermined | 9 | 19.7 | 2.2 | 1.2 [1.1-1.6] |

n = number of participants

**Table S10**. Estimated mean and median number of human-animal contacts for each age-group / residence population size combination from the truncated negative binomial part of the hurdle model. The median and interquartile range [IQR] corresponds to the value displayed in the contact matrix in Fig. 3F and describe the distribution and heterogeneity of participant-specific fitted values within each subgroup.

| Residence population size | n | Estimated total contacts | Estimated mean contacts | Estimated median contacts [IQR] |
| --- | --- | --- | --- | --- |
| **Age 65-70** | | | | |
| Rural area | 133 | 371.2 | 2.8 | 0.9 [0.8-2.2] |
| Medium-sized cities | 175 | 203 | 1.2 | 0.7 [0.7-1.1] |
| Metropolitan areas | 212 | 211.3 | 1 | 0.7 [0.6-0.8] |
| **Age 50-64** | | | | |
| Rural area | 438 | 1081 | 2.5 | 1.1 [1.0-2.6] |
| Medium-sized cities | 440 | 747.9 | 1.7 | 0.9 [0.8-2.1] |
| Metropolitan areas | 482 | 657.7 | 1.4 | 0.9 [0.7-1.6] |
| **Age 35-49** | | | | |
| Rural area | 309 | 1154.2 | 3.7 | 1.0 [0.9-2.4] |
| Medium-sized cities | 343 | 864.3 | 2.5 | 0.9 [0.7-2.0] |
| Metropolitan areas | 428 | 700.8 | 1.6 | 0.8 [0.7-1.8] |
| **Age 18-34** | | | | |
| Rural area | 241 | 816.6 | 3.4 | 1.2 [0.9-2.7] |
| Medium-sized cities | 400 | 993.8 | 2.5 | 0.9 [0.8-2.1] |
| Metropolitan areas | 683 | 4900.6 | 7.2 | 0.8 [0.7-1.9] |
| **Age 3-17** | | | | |
| Rural area | 271 | 739.3 | 2.7 | 1.0 [0.9-2.5] |
| Medium-sized cities | 338 | 947 | 2.8 | 0.9 [0.7-2.0] |
| Metropolitan areas | 429 | 1088.4 | 2.5 | 0.8 [0.7-1.9] |

n = number of participants

**Table S11**. Results of the negative multinomial regression models for the ‘pet model’ and ‘farm model’: global predictor-level statistical significance using Wald tests. NA: Not analyzed in the model. Coefficients presented are related to *SI Appendix* Fig. S6.

| | | **Pet model** | | **Farm model** | |
|---|---|---|---|---|---|
| **Variable** | **Categories** | **Wald statistic** | ***p*-value** | **Wald statistic** | ***p*-value** |
| Human age group | 3-17 years | 54.29 | <0.001 | 10.43 | 0.034 |
| | 18-34 years | 42.77 | <0.001 | 56.00 | <0.001 |
| | 35-49 years | 40.95 | <0.001 | 16.71 | 0.002 |
| | 50-64 years | 12.79 | 0.005 | 18.85 | <0.001 |
| | 65-70 years | baseline | - | - | - |
| Residence population size | Rural | NA | NA | 16.26 | 0.003 |
| | Medium-sized cities | baseline | - | - | - |
| | Metropolitan areas | NA | NA | 22.89 | <0.001 |
| Number of human-human contacts | < 5 individuals | baseline | - | - | - |
| | 6-10 individuals | NA | NA | 30.66 | <0.001 |
| | 11-20 individuals | NA | NA | 23.75 | <0.001 |
| | 21-40 individuals | NA | NA | 25.34 | <0.001 |
| | > 40 individuals | NA | NA | 62.79 | <0.001 |
| | Unknow | NA | NA | 16.23 | 0.003 |
| Settings for contact | At home | baseline | - | - | - |
| | Leisure/volunteering | 743.08 | <0.001 | 46.03 | <0.001 |
| | Occupational | 682.55 | <0.001 | 114.64 | <0.001 |

**Table S12**. Estimated mean and median number of human-animal contacts in the occupational group, for each age-group / animal species combination from the negative multinomial regression model for pet animals. The median and interquartile range [IQR] corresponds to the value displayed in the contact matrix in Fig. 4A and describe the distribution and heterogeneity of participant-specific fitted values within each subgroup. Noted that for these contacts at work we only considered age groups above 18 years-old.

| Occupational group | Estimated total contacts | Estimated mean contacts | Estimated median contacts [IQR] |
| --- | --- | --- | --- |
| **Age 65-70 (n = 3)** | | | |
| Cats | 4.7 | 1.6 | 1.6 [1.6-1.6] |
| Dogs | 6.2 | 2.1 | 2.1 [2.1-2.1] |
| Other pets | 0.7 | 0.2 | 0.2 [0.2-0.2] |
| **Age 50-64 (n = 42)** | | | |
| Cats | 73.9 | 1.8 | 1.8 [1.8-1.8] |
| Dogs | 104.2 | 2.5 | 2.5 [2.5-2.5] |
| Other pets | 10.6 | 0.3 | 0.3 [0.3-0.3] |
| **Age 35-49 (n = 71)** | | | |
| Cats | 117.5 | 1.7 | 1.7 [1.7-1.7] |
| Dogs | 174.5 | 2.5 | 2.5 [2.5-2.5] |
| Other pets | 43 | 0.6 | 0.6 [0.6-0.6] |
| **Age 18-34 (n = 108)** | | | |
| Cats | 201.4 | 1.9 | 1.9 [1.9-1.9] |
| Dogs | 237.3 | 2.2 | 2.2 [2.2-2.2] |
| Other pets | 62.5 | 0.6 | 0.6 [0.6-0.6] |
| **All age groups (n = 224)** | | | |
| Cats | 397.4 | 1.8 | 1.8 [1.7-1.9] |
| Dogs | 522.3 | 2.3 | 2.5 [2.2-2.5] |
| Other pets | 116.9 | 0.5 | 0.6 [0.6-0.6] |

n = number of participants

**Table S13**. Estimated mean and median number of human-animal contacts in the non-occupational group**,** for each age-group / animal species combination from the negative multinomial regression model for pet animals. The median and interquartile range [IQR] corresponds to the value displayed in the contact matrix in Fig. 4B and describe the distribution and heterogeneity of participant-specific fitted values within each subgroup.

| Non-occupational group | Estimated total contacts | Estimated mean contacts | Estimated median contacts [IQR] |
| --- | --- | --- | --- |
| **Age 65-70 (n = 514)** | | | |
| Cats | 531.3 | 1.0 | 0.9 [0.9-1.3] |
| Dogs | 388.3 | 0.8 | 0.5 [0.5-1.2] |
| Other pets | 48.3 | 0.1 | 0.1 [0.1-0.1] |
| **Age 50-64 (n = 1,307)** | | | |
| Cats | 1507.3 | 1.2 | 1.0 [1.0-1.5] |
| Dogs | 1136.9 | 0.9 | 0.6 [0.6-1.5] |
| Other pets | 127.9 | 0.1 | 0.1 [0.1-0.1] |
| **Age 35-49 (n = 997)** | | | |
| Cats | 1050.2 | 1.1 | 1.0 [1.0-1.0] |
| Dogs | 803.2 | 0.8 | 0.6 [0.6-0.6] |
| Other pets | 227.4 | 0.2 | 0.2 [0.2-0.2] |
| **Age 18-34 (n = 1,209)** | | | |
| Cats | 1465.5 | 1.2 | 1.1 [1.1-1.6] |
| Dogs | 912.8 | 0.8 | 0.6 [0.6-1.3] |
| Other pets | 268.2 | 0.2 | 0.2 [0.2-0.3] |
| **Age 3-17 (n = 1,025)** | | | |
| Cats | 1211.8 | 1.2 | 1.1 [1.1-1.6] |
| Dogs | 842.6 | 0.8 | 0.6 [0.6-1.4] |
| Other pets | 266.6 | 0.3 | 0.2 [0.2-0.3] |
| **All age groups (n = 5,052)** | | | |
| Cats | 5766.1 | 1.1 | 1.1 [1.0-1.3] |
| Dogs | 4083.9 | 0.8 | 0.6 [0.6-1.2] |
| Other pets | 938.3 | 0.2 | 0.2 [0.1-0.2] |

n = number of participants

**Table S14**. Estimated mean and median number of human-animal contacts in the occupational group, for each age-group / animal species combination from the negative multinomial regression model for farm animals. The median and interquartile range [IQR] corresponds to the value displayed in the contact matrix in Fig. 4C and describe the distribution and heterogeneity of participant-specific fitted values within each subgroup. Noted that for these contacts at work we only considered age groups above 18 years-old.

| Occupational group | Estimated total contacts | Estimated mean contacts | Estimated median contacts [IQR] |
| --- | --- | --- | --- |
| **Age 65-70 (n = 1)** | | | |
| Poultry | 7.4 | 7.4 | 7.4 [7.4-7.4] |
| Pigs | 0.1 | 0.1 | 0.1 [0.1-0.1] |
| Domestic ruminants | 1.9 | 1.9 | 1.9 [1.9-1.9] |
| Equines | 0.8 | 0.8 | 0.8 [0.8-0.8] |
| **Age 50-64 (n = 4)** | | | |
| Poultry | 25.1 | 6.3 | 7.2 [6.3-7.2] |
| Pigs | 0 | 0 | 0.0 [0.0-0.0] |
| Domestic ruminants | 69.8 | 17.4 | 22.2 [17.4-22.2] |
| Equines | 4.6 | 1.2 | 0.9 [0.9-1.2] |
| **Age 35-49 (n = 10)** | | | |
| Poultry | 45 | 4.5 | 4.2 [3.5-5.3] |
| Pigs | 4.9 | 0.5 | 0.4 [0.2-0.6] |
| Domestic ruminants | 61.3 | 6.1 | 5.5 [3.5-5.8] |
| Equines | 13.8 | 1.4 | 1.3 [1.1-1.8] |
| **Age 18-34 (n = 11)** | | | |
| Poultry | 31.5 | 2.9 | 3.3 [2.3-3.4] |
| Pigs | 5.3 | 0.5 | 0.2 [0.1-0.3] |
| Domestic ruminants | 138.4 | 12.6 | 7.5 [7.4-13.1] |
| Equines | 32.8 | 3.0 | 2.6 [1.6-4.1] |
| **All age groups (n = 26)** | | | |
| Poultry | 108.9 | 4.2 | 3.5 [3.2-5.3] |
| Pigs | 10.3 | 0.4 | 0.2 [0.1-0.4] |
| Domestic ruminants | 271.3 | 10.4 | 7.4 [4.8-14.7] |
| Equines | 52.0 | 2.0 | 1.5 [1.1-2.5] |

n = number of participants

**Table S15**. Estimated mean and median number of human-animal contacts in the non-occupational group, for each age-group / animal species combination from the negative multinomial regression model for farm animals. The median and interquartile range [IQR] corresponds to the value displayed in the contact matrix in Fig. 4D and describe the distribution and heterogeneity of participant-specific fitted values within each subgroup.

| Non-occupational group | Estimated total contacts | Estimated mean contacts | Estimated median contacts [IQR] |
| --- | --- | --- | --- |
| **Age 65-70 (n = 23)** | | | |
| Poultry | 58.7 | 2.6 | 2.5 [2.4-3.0] |
| Pigs | 1.6 | 0.1 | 0.0 [0.0-0.1] |
| Domestic ruminants | 3.5 | 0.2 | 0.2 [0.1-0.2] |
| Equines | 15.2 | 0.7 | 0.7 [0.4-1.0] |
| **Age 50-64 (n = 78)** | | | |
| Poultry | 204.5 | 2.6 | 2.7 [2.4-3.1] |
| Pigs | 0 | 0 | 0.0 [0.0-0.0] |
| Domestic ruminants | 110.5 | 1.4 | 1.1 [0.5-1.9] |
| Equines | 42.3 | 0.5 | 0.4 [0.4-0.7] |
| **Age 35-49 (n = 73)** | | | |
| Poultry | 138 | 1.9 | 2.0 [1.3-2.4] |
| Pigs | 13.3 | 0.2 | 0.1 [0.1-0.2] |
| Domestic ruminants | 63.9 | 0.9 | 0.7 [0.4-1.0] |
| Equines | 64.1 | 0.9 | 0.6 [0.5-1.1] |
| **Age 18-34 (n = 53)** | | | |
| Poultry | 64.6 | 1.2 | 1.2 [1.0-1.5] |
| Pigs | 3.2 | 0.1 | 0.0 [0.0-0.1] |
| Domestic ruminants | 81 | 1.5 | 1.3 [0.7-2.0] |
| Equines | 90.6 | 1.7 | 1.6 [1.0-2.2] |
| **Age 3-17 (n = 77)** | | | |
| Poultry | 209.9 | 2.7 | 2.9 [1.8-3.3] |
| Pigs | 2.9 | 0 | 0.0 [0.0-0.0] |
| Domestic ruminants | 36.4 | 0.5 | 0.4 [0.2-0.6] |
| Equines | 45 | 0.6 | 0.5 [0.3-0.8] |
| **All age groups (n = 304)** | | | |
| Poultry | 675.7 | 2.2 | 2.2 [1.5-2.9] |
| Pigs | 21.1 | 0.1 | 0.02 [1.7e-11-0.1] |
| Domestic ruminants | 295.2 | 1.0 | 0.6 [0.4-1.3] |
| Equines | 257.1 | 0.8 | 0.6 [0.4-1.0] |

n = number of participants

#### SI References


1. Insee, Population au 1er janvier par sexe et âge détaillé (en années révolues) − Séries depuis 1991 pour la France et 1901 pour la France métropolitaine. *Situat. Démographique En 2025 En Sér. Longues* (2026). Available at: https://www.insee.fr/fr/statistiques/8999013?sommaire=8999231 [Accessed 2 December 2026].
